# proGWAS*: a new tool from the Global Parkinson’s Genetics Program (GP2) to* conduct large-scale multi-phenotype genetic association analyses

**DOI:** 10.64898/2026.12.02.26369488

**Authors:** Oiher Serrano-Asensio, Nolia Lumley, Emily Navarro-Jones, Alejandro Martinez-Carrasco, Michael Ta, Nicole Kuznetsov, Dan Vitale, Manuela Tan, Hampton L. Leonard, Lietsel Jones, Mary B. Makarious, Marie Vidailhet, Daniel Weintraub, Edward A. Fon, Pablo Mir, Enza Maria Valente, Bruce Chase, Katerina Markopoulou, Christine Klein, Alexander Balck, Roy N. Alcalay, Cyrus Zabetian, PPMI, Jean-Christophe Corvol, Thomas Gasser, Maria Teresa Periñan, Raquel Real, Hirotaka Iwaki, Huw R. Morris, the Global Parkinson’s Genetics Program (GP2)

## Abstract

**Objectives:** To analyse the genetics of Parkinson’s disease (PD) severity and progression in the Global Parkinson’s Genetics Program (GP2) release 12 dataset using *proGWAS*, a novel Nextflow pipeline that makes cross-sectional and longitudinal genome-wide association studies (GWAS) accessible, scalable, and reproducible.

**Methods:** We selected participants with PD of non-Finnish European ancestry with available genetic and clinical data. *proGWAS* was used to perform cross-sectional GWAS using baseline data from nine clinical rating scales. We also performed a linear mixed-effects model (LMM-GALLOP) and Cox proportional hazards (CoxPH) GWAS using longitudinal Schwab and England Activities of Daily Living (SEADL) scale data. Covariates included sex, age, disease duration, and the first three genetic principal components (PCs). Per-cohort GWAS were meta-analysed using METAL, followed by FUMA annotation to identify lead SNPs.

**Results:** We included 11,881 participants with PD across 13 cohorts, with phenotype-specific sample sizes ranging from 733 to 7,053. Baseline cross-sectional meta-analyses identified genome-wide significant associations with lower H&Y scores (rs162633), lower MMSE scores (rs78432882, rs148177109, rs1006702, and rs147058547), and higher MDS-UPDRS Part I (rs566821502) and Part II (rs62188582) scores. Longitudinal Cox proportional hazards (CoxPH) analyses identified three variants associated with an increased hazard of reaching a SEADL score <80%, including rs140634476 in *SYT5*. LMM-GALLOP analyses identified 12 variants associated with a faster decline in SEADL scores, including the intronic variants rs1800158 in *LRP1* and rs80001943 in *SNCA*.

**Conclusions:** *proGWAS* enabled efficient execution of multiple cross-sectional and longitudinal PD GWAS within a single reproducible workflow using the large harmonised dataset available in GP2. Although we found several significant associations, many were low-frequency variants with large effect sizes, requiring replication in independent cohorts. The phenotypes examined represent only a subset of those available in GP2, and we anticipate further multi-ancestry analyses of diverse outcomes as the GP2 dataset grows.

## INTRODUCTION

Parkinson’s disease (PD) is a complex neurodegenerative disease that is partially influenced by genetics regarding susceptibility, severity, and progression^1,2^. Several case-control genome-wide association studies (GWAS) have been performed to identify common PD risk variants^3^. Most recently, the 2025 Global Parkinson’s Genetics Program (GP2) GWAS identified 157 independent signals at 134 risk loci in a large collaborative study including 63,555 PD cases, 17,700 proxy cases with a family history of PD, and 1,746,386 controls^4^. These findings, combined with rare genetic variation mostly identified in family-based studies, have been informative in understanding the contribution of genetic variation to disease pathogenesis^5^.

PD is clinically heterogeneous, with variation in age at onset and the frequency and severity of motor and non-motor features, such as dementia, neuropsychiatric features, and autonomic dysfunction^2^. Some PD patients present with hyposmia and REM sleep behaviour disorder (RBD) years before the onset of characteristic motor features. PD is also associated with cognitive impairment, with up to 80% of patients developing dementia after 20 years, and patients with PD dementia (PDD) having higher rates of cortical Lewy body pathology and Alzheimer’s disease co-pathology than patients who have not developed dementia^6^. Defining the basis of variation in PD phenotype and progression could enable early detection and treatment of complications and potentially inform the development of disease-modifying therapeutic approaches.

One approach to understanding disease severity and progression is to correlate clinical markers with genetic variation in candidate genes, such as known PD-risk genes. *GBA1* variants are commonly associated with worse baseline phenotype and hyposmia and faster progression to adverse events such as dementia, severe motor impairment, and death^7–11^. In contrast, *LRRK2* variants have been associated with slower motor decline and longer life expectancy^12^. Although not a PD-risk gene, the *APOE* ε4 allele has been consistently associated with the risk of developing PDD, which is only partly explained by AD co-pathology^13,14^, and has also been associated with overall shorter survival^9–11^. However, aside from *GBA1* and *LRRK2*, most PD common variant risk GWAS loci are not known to influence disease phenotype or progression. Another approach to identifying genetic markers of PD severity and progression is to perform case-case GWAS. Variants in *LRP1B* have been associated with a higher risk for PDD^9^, and variants in *RIMS2* and *WWOX* have been associated with faster cognitive decline^11^, and variants in *SLC44A1, MORN1*, *ASNS*, *PDE5A*, and *XPO1* have been associated with motor progression^10,15^. However, importantly, these loci have not been consistently replicated and therefore should be interpreted with caution. Several limitations arise in these analyses, including small sample sizes, inconsistent clinical data collection and harmonisation, variation in genotyping and imputation methods, and the complexity of implementing standardised GWAS with existing bioinformatics tools.

Here, we describe the harmonised GP2 Release 12 clinical dataset and introduce *proGWAS*, a bioinformatics tool that makes end-to-end cross-sectional and longitudinal GWAS accessible, scalable, and reproducible. *proGWAS* is based on the harmonised GP2 approach to GWAS and is designed to reduce user systematic errors that can arise from manual processing. The GP2 dataset, comprising more than 140,000 participants with standardised genetic and clinical data, including over 60,000 PD patients, represents a significant opportunity to accelerate genotype-phenotype association analyses. We used *proGWAS* to conduct a large-scale proof-of-concept analysis of PD severity and progression across multiple clinical phenotypes in the GP2 dataset.

## METHODS

### proGWAS tool

*proGWAS* (https://zenodo.org/records/24497164)^16^ is a tool developed by GP2 that enables users to perform efficient and reproducible GWAS in an accessible manner. *proGWAS* covers all the necessary steps to perform three types of analyses: Generalised Linear Model (GLM), longitudinal Linear Mixed-Effects Model (LMM) powered by GALLOP^17^, and Cox Proportional Hazards model (CoxPH) (Supplementary Figure 1). The *proGWAS* tool was developed using Nextflow domain-specific language version 2 (DSL2)^18,19^, exploiting its parallelisation capabilities to accelerate time-consuming end-to-end GWAS analyses. It ensures workflow portability and reproducibility through containerisation using the Docker software platform. In addition to local execution (on a personal desktop or distributed cluster *via* Slurm), *proGWAS* supports cloud-based execution on Google Cloud Batch, enabling scalability for large genomic datasets. A detailed description of the *proGWAS* tool is provided in Supplementary Methods (Supplementary Methods). Usage instructions and updates to the *proGWAS* tool can be accessed via the GitHub page (https://github.com/GP2code/progwas-pipeline)^20^.

### Clinical data and sample selection

The GP2 Release 12 dataset (https://doi.org/10.5281/zenodo.20932193)^21^ includes 147,451 individuals with both genetic and core clinical data. Of these, 53,869 have extended clinical data, including age at diagnosis, age of onset, and clinical assessment scale data. Clinical data from participating cohorts are harmonised into a standardised dataset using the GP2 data dictionary (GP2 Data Dictionary Version 1.1, https://zenodo.org/records/17080390)^22^, following the standard GP2 harmonisation and quality control (QC) pipeline (GitHub link pending).

Additional post-harmonisation clinical data validation included verifying data types, value ranges, and outliers with collaborating cohorts, and removing duplicate sample ID/visit pairs (GitHub link pending). This final GP2 post-QC clinical data set is available on AMP-PDRD (https://amp-pdrd.org/)^23^.

Samples from GP2 Release 12 were selected based on the following criteria: diagnosis of PD (based on the latest recorded diagnosis), non-Finnish European ancestry based on GenoTools ancestry prediction^24^, non-missing sex and non-missing age at sample collection, and available clinical scale data for any of the scales analysed. Participants with an age of onset or age at sample collection below 20 or above 100 years were excluded, as these values are inconsistent with the expected age range for typical PD. Additionally, cases with inconsistent age-at-onset and age-at-diagnosis information were removed. For cases with missing age at onset, it was imputed from age at diagnosis, using a mean delay between symptom onset and diagnosis of 2.72 years observed across all the GP2 European PD participants (n = 16,284). Disease duration at each visit was calculated as the difference between age at baseline and age of onset. We also checked the ranges and distributions of scores in individual cohorts for each variable of interest to verify correct data harmonisation, and cohort-level data that did not match the expected scale levels or ranges were excluded (GitHub pending). This resulted in a final sample of 11,881 GP2 study participants of EUR ancestry with available genetic and clinical data (Supplementary Figure S2).

### Genotyping and genetic QC

We used genotyping data from the GP2 Release 12 dataset^21^, generated using the NeuroBooster Array (NBA) and imputed with TOPMed following standardised GP2 genetic quality control as previously described^25,26^. We used GenoTools^24^ to assign ancestry labels after quality control, and only non-Finnish Europeans were included in this study. We performed additional quality-control steps using the *proGWAS* QC module with specified parameters. We excluded non-autosomal and singleton variants, and variants or samples with missingness > 5%. We included imputed variants with an R² ≥ 0.3 and case minor allele frequency > 1%. 6,694,344 variants were retained after QC. Related individuals were filtered out using a kinship coefficient threshold of 0.177 to remove first-degree relatives. Genetic principal components (PCs) were calculated to account for population structure. Q-Q plots were generated, and genomic inflation factors were calculated. Further information on the *proGWAS* QC workflow and specification of QC parameters can be found on the *proGWAS* GitHub page (https://github.com/GP2code/progwas-pipeline).

### Clinical outcomes

For this study, we selected nine clinical assessment scales: Movement Disorders Society Unified Parkinson’s Disease Rating Scale (MDS-UPDRS) Part I (non-motor aspects or experiences of daily living), Part II (motor aspects or experiences of daily living), Part III (motor examination; recorded in the on-state for treated participants), Hoehn and Yahr stage (H&Y), Montreal Cognitive Assessment (MoCA), Mini-Mental State Examination (MMSE), Schwab and England Activities of Daily Living (SEADL), REM sleep Behaviour Disorder Screening Questionnaire (RBDSQ), and the University of Pennsylvania Smell Identification Test (UPSIT). Cohorts with fewer than 100 participants with available data for a given phenotype were excluded from the corresponding analysis. We included data from the following thirteen cohorts for cross-sectional baseline analyses: COPN, CORIELL, DODONA, ICEBERG, NSPARK, PDGEN, PDGNRTN, PPMI, PROMO-EPIPARK, SP-SEV, TUEPAC, UPENNU19, and VETPD (Supplementary Table 1). Additionally, PPMI and DODONA were used in the longitudinal SEADL LMM-GALLOP and CoxPH analyses, resulting in 1,223 samples with SEADL data from at least 3 visits.

### Disease severity and progression GWAS and meta-analysis

We used *proGWAS* to perform multiple PD GWAS across a range of quantitative clinical outcomes. We investigated the genetic contribution to PD severity by performing cross-sectional GLMs using the following baseline clinical measures: MDS-UPDRS Parts I-III, H&Y, MoCA, MMSE, SEADL, UPSIT, and RBDSQ. Data availability for each outcome is described in detail in Supplementary Table 1. Per-phenotype GWAS were performed separately in each cohort and subsequently meta-analysed to identify genome-wide significant loci, defined as p < 5 × 10^-8^. Additionally, we studied the impact of genetic variants on PD progression by performing LMM-GALLOP and CoxPH analyses using longitudinal SEADL scores from individuals with ≥ 3 visits. For the CoxPH survival analysis, we defined loss of functional independence as SEADL < 80%, as previously described^27^. For all GWAS, sex, age at baseline, disease duration at baseline (in years), and the first three genetic PCs were used as covariates.

We used METAL software^28^ (version released on 2020/05/05; RRID: SCR_002013) to meta-analyse cohort-level GWAS results, a feature incorporated into *proGWAS*. We applied a fixed-effect inverse-variance-weighted (IVW) meta-analysis, in which SNP-specific effect estimates were weighted by the inverse of their estimated variance. To assess consistency of allelic effects across cohorts, we filtered out heterogeneous variants based on Cochran’s statistic (test of heterogeneity of allelic effects) and I^2^ (a quantification of the extent of heterogeneity in allelic effects across GWASs). SNP-level estimates were excluded if the *P*-value for Cochran’s Q-test for heterogeneity was < 0.05 and the I^2^ statistic was > 80%. In addition, we filtered meta-analysis results to only include genetic variants that were available for at least 2 cohorts (HetDf ≥ 1).

### Functional annotation of genetic association results

To annotate genome-wide association results, we used the Functional Mapping and Annotation (FUMA) v1.8.2 platform^29^. Using FUMA’s SNP2GENE feature, we identified genome-wide significant SNPs using a cutoff of p < 5×10⁻⁸. Independent SNPs were identified within linkage disequilibrium (LD) blocks separated by a maximum of 250kb from one another using a threshold of r^2^ ≥ 0.6. For each LD block, lead SNPs were selected using an LD threshold of r^2^ ≥ 0.1. Genomic risk loci are then defined by the top lead SNP (i.e., the one with the lowest P-value). LD was estimated using the 1000 Genomes Project Phase 3 EUR Genome Reference panel. Independent genomic risk loci were annotated separately using the latest version of Ensembl VEP v.116^30^. We performed colocalization analyses against cis-eQTL data from GTEx v10 (Whole Blood and Brain) and MetaBrain (all regions), as well as GTEx v8 data for 54 specific tissue types and 30 general tissue types^31,32^. Finally, we performed gene enrichment analysis using MAGMA v1.08^33^, using a symmetric 10kb gene window size to determine the SNPs that fall on the gene boundaries.

### Power analysis

Statistical power was derived using the power analysis workflow of *proGWAS*, which assumes an additive model and implements the non-centrality parameter (NCP) framework^34^. Under this framework, to achieve 80% power at a significance threshold of α = 5×10⁻⁸, the required non-centrality parameter is fixed at λ = 39.601. This allows us to calculate the minimum detectable per-allele effect at a given MAF and sample size for each clinical scale, using the residual phenotype standard deviation (SD) after adjusting for covariates. For example, at the lowest MAF threshold of 1% and a significance level of α = 5 × 10⁻⁸, given an average imputation quality of r² = 0.7, the UPDRS part I GLM meta-analysis (N = 2,044) had 80% power to detect an R² of 1.94%, equivalent to a per-allele effect of β = 1.18 SD, or 6.17 points out of 52 total points on the UPDRS part I scale. Corresponding thresholds for all phenotypes and designs are reported in Supplementary Table 5.

## RESULTS

Following sample selection and QC, we aggregated data from 11,881 PD patients across 13 cohorts, each ranging in size from 146 to 2,928 participants, recruited in Europe, North and South America (Supplementary Figure S2). The average baseline age per cohort ranged from 59.4 to 73.6 years, and disease duration ranged from 3.2 to 10.9 years. The average baseline MDS-UPDRS III score was 24.8, and on average, 18% of participants were Hoehn and Yahr stage 3-5 at baseline (Table 1). Per-scale GWAS meta-analysis sample sizes ranged from 733 to 7,053 (Supplementary Table S1), with an average sample size of 2,721.

**Table 1.** Summary of clinical and demographic features at baseline across 11,881 European PD cases in GP2. Breakdown of sample numbers by GP2 cohort and clinical scale. Mean values and value ranges are provided in parentheses, as well as percentages when appropriate.

| **Cohort** | **COPN** | **CORIELL** | **DODONA** | **ICEBERG** | **NSPARK** | **PDGEN** | **PDGNRTN** | **PPMI** | **PROMO-EPIPARK** | **SP-SEV** | **TUEPAC** | **UPENNU19** | **VETPD** | **Total** |
|---|---|---|---|---|---|---|---|---|---|---|---|---|---|---|
| **Country** | Canada | US | US | France | France | Italy | North and South America | Mutltiple | Germany | Spain | Germany | US | US |  |
| **N** | 359 | 2928 | 463 | 146 | 1087 | 389 | 714 | 997 | 494 | 363 | 1743 | 201 | 746 | 11881 |
| **Age at baseline, years (mean, min-max values)** | 66.0 (36.0 to 88.0) | 63.1 (22.0 to 95.0) | 72.9 (43.0 to 94.2) | 62.3 (42.0 to 80.0) | 59.4 (31.0 to 88.0) | 65.8 (39.0 to 88.0) | 67.2 (35.0 to 92.0) | 64.3 (29.7 to 93.6) | 67.3 (29.0 to 90.0) | 60.8 (35.0 to 84.0) | 62.8 (24.0 to 85.0) | 72.0 (51.8 to 98.3) | 73.6 (33.0 to 93.0) | 64.7 (22.0 to 98.3) |
| **Age at motor onset, years (mean, min-max values)** | 57.7 (26.0 to 82.0) | 55.0 (21.0 to 91.0) | 67.8 (30.0 to 94.0) | 59.2 (37.0 to 79.0) | 52.2 (23.3 to 86.3) | 56.5 (25.0 to 84.0) | 58.1 (21.0 to 85.0) | 59.9 (22.0 to 83.7) | 59.3 (26.0 to 81.0) | 53.7 (24.0 to 79.0) | 55.7 (23.0 to 85.0) | 62.0 (38.0 to 83.0) | 62.7 (21.0 to 88.0) | 57.2 (21.0 to 94.0) |
| **Disease duration, years since onset (mean, min-max values)** | 8.3 (1.0 to 29.0) | 8.2 (0.0 to 54.0) | 5.0 (0.0 to 42.1) | 3.2 (0.0 to 20.0) | 7.2 (1.7 to 46.7) | 9.3 (1.0 to 47.0) | 9.1 (0.0 to 48.0) | 4.4 (0.3 to 28.1) | 8.0 (0.0 to 31.0) | 7.1 (0.0 to 36.0) | 7.1 (0.0 to 46.0) | 10.0 (0.7 to 39.1) | 10.9 (0.0 to 55.0) | 7.5 (0.0 to 57.0) |
| **Male sex (%)** | 238 (66%) | 1841 (63%) | 298 (64%) | 91 (62%) | 650 (60%) | 245 (63%) | 407 (57%) | 616 (62%) | 303 (61%) | 228 (63%) | 1111 (64%) | 138 (69%) | 716 (96%) | 7654 (64%) |
| **MDS-UPDRS I (0-52)** | 10.3 (0.0 to 28.0) | - | - | 9.4 (1.0 to 26.0) | 9.7 (0.0 to 36.0) | - | - | 6.4 (0.0 to 30.0) | - | - | - | - | - | 8.4 (0.0 to 36.0) |
| **MDS-UPDRS II (0-52)** | 10.3 (0.0 to 33.0) | - | - | 8.2 (1.0 to 19.0) | 9.0 (0.0 to 44.0) | - | - | 6.6 (0.0 to 30.0) | - | - | - | - | - | 8.1 (0.0 to 44.0) |
| **MDS-UPDRS III (0-132)** | 29.1 (0.0 to 81.0) | - | - | 27.7 (10.0 to 62.0) | 21.8 (1.0 to 68.0) | - | 23.2 (0.0 to 74.0) | 22.3 (2.0 to 78.0) | - | - | - | 29.8 (5.8 to 85.0) | 36.9 (4.0 to 94.0) | 24.8 (0.0 to 94.0) |
| **Hoehn and Yahr stage 3-5 (%)** | 83 (24%) | 316 (23%) | 112 (25%) | 7 (5%) | 87 (8%) | 16 (14%) | - | 14 (1%) | 204 (48%) | 35 (17%) | 120 (9%) | - | 333 (45%) | 1327 (18%) |
| **MoCA (0-30)** | 26.1 (8.0 to 30.0) | - | 25.0 (6.0 to 30.0) | - | 26.7 (6.0 to 30.0) | 21.7 (7.0 to 30.0) | 26.4 (7.0 to 30.0) | 27.0 (17.0 to 30.0) | 24.1 (8.0 to 30.0) | 21.9 (5.0 to 30.0) | - | - | 23.7 (9.0 to 30.0) | 25.4 (5.0 to 30.0) |
| **MMSE (0-30)** | - | 28.3 (6.0 to 30.0) | - | 29.1 (26.0 to 30.0) | - | 27.4 (15.0 to 30.0) | - | - | - | 27.6 (16.0 to 30.0) | - | - | - | 28.2 (6.0 to 30.0) |
| **SEADL (0-100)** | - | - | 85.4 (30.0 to 100.0) | 90.5 (80.0 to 100.0) | 89.6 (30.0 to 100.0) | - | - | 93.3 (50.0 to 100.0) | 79.2 (30.0 to 100.0) | - | - | - | - | 88.9 (30.0 to 100.0) |
| **UPSIT (0-40)** | - | - | - | 22.3 (9.0 to 37.0) | - | 18.0 (6.0 to 34.0) | - | 23.3 (7.0 to 40.0) | - | - | - | - | - | 22.4 (6.0 to 40.0) |
| **RBD-SQ (0-13)** | - | - | - | - | - | - | - | 4.2 (0.0 to 13.0) | - | - | - | - | - | 4.2 (0.0 to 13.0) |

### Large-scale cross-sectional meta-analysis of European Parkinson’s disease patients reveals variants associated with disease severity and cognitive features

To assess the effects of genetic variants on Parkinson’s disease severity, we performed cross-sectional GLM GWAS using baseline data from 9 clinical outcomes across available cohorts within the GP2 dataset. We identified seven genomic risk loci reaching genome-wide significance (p < 5 × 10⁻⁸) across four of the nine clinical traits examined (Table 2). All other nominal associations are found in Supplementary Table S2.

**Table 2.** Genome-wide significant loci in proGWAS meta-analysis of 9 clinical traits in 11,881 PD patients. Summary statistics are reported for the loci reaching (P < 5 × 10⁻8) in the fixed-effects inverse-variance-weighted meta-analysis across all datasets. SNP, single nucleotide polymorphism identifier (CHR:BP:REF:ALT, GRCh38); rsID, reference SNP identifier. Annotations for the nearest gene, consequence, protein position and amino-acid change are taken from Ensembl VEP. CHR, chromosome; BP, base pair position; REF, Reference allele; ALT, Alternative allele; EAF, Effect allele frequency. Effect estimates (BETA) and Standard error (SE) are reported with respect to the effect allele. Heterogeneity across contributing studies was assessed using the I² statistic: HetISq, percentage of total variation due to between-study heterogeneity; HetPVal, p-value for HetISq score. IndSigSNPs, rsIDs of independent significant SNPs taken from FUMA (P < 5 × 10⁻⁸; r² < 0.6); LeadSNPs, rsIDs of lead SNPs (independent significant SNPs at r² < 0.1) taken from FUMA.

| **Clinical Scale** | **TotalSampleSize** | **SNP** | **rsID** | **Nearest Gene** | **Consequence** | **CHR** | **POS** | **REF** | **ALT** | **Effect Allele** | **EAF** | **BETA** | **StdErr** | **P-value** | **HetISq** | **HetPVal** | **CADD_PHRED** | **IndSigSNPs** | **LeadSNPs** | **IMPUTED** | **Imputation Quality (R<sup>2</sup>)** |
|---|---|---|---|---|---|---|---|---|---|---|---|---|---|---|---|---|---|---|---|---|---|
| Hoehn & Yahr | 7053 | chr18:26909098:G:A | rs162633 | *CHST9* | 3_prime_UTR_variant | chr18 | 26909098 | G | A | G | 0.19 | -0.07 | 0.01 | 1.49E-08 | 0 | 0.4723 | 5.548 | rs162633 | rs162633 | TRUE | 0.98 |
| MMSE | 1643 | chr3:166668485:C:T | rs78432882 | *RN7SKP298* | downstream_gene_variant | chr3 | 166668485 | C | T | T | 0.01 | -2.33 | 0.40 | 4.33E-09 | 61.4 | 0.07517 | 0.033 | rs78432882 | rs78432882 | TRUE | 0.99 |
| MMSE | 1643 | chr1:18585228:C:T | rs148177109 |  | intergenic_variant | chr1 | 18585228 | C | T | T | 0.04 | -1.23 | 0.21 | 9.13E-09 | 0 | 0.9013 | 2.872 | rs148177109 | rs148177109 | TRUE | 0.95 |
| MMSE | 1643 | chr17:50962107:T:G | rs1006702 | *SPAG9* | downstream_gene_variant | chr17 | 50962107 | T | G | G | 0.01 | -2.29 | 0.41 | 2.26E-08 | 0 | 0.9103 | 16.06 | rs1006702 | rs1006702 | TRUE | 0.93 |
| MMSE | 1643 | chr4:166710888:T:C | rs147058547 |  | intergenic_variant | chr4 | 166710888 | T | C | C | 0.01 | -2.65 | 0.48 | 2.48E-08 | 34.9 | 0.215 | 3.803 | rs147058547 | rs147058547 | TRUE | 0.73 |
| MDS-UPDRS pI | 2039 | chr19:53515658:C:T | rs566821502 | *ZNF331* | intron_variant,genic_upstream_transcript_variant | chr19 | 53515658 | C | T | T | 0.01 | 5.27 | 0.89 | 3.02E-09 | 40.3 | 0.1873 | 1.025 | rs566821502 | rs566821502 | TRUE | 0.72 |
| MDS-UPDRS pII | 2058 | chr2:239253363:T:C | rs62188582 | *HDAC4* | intron_variant | chr2 | 239253363 | T | C | C | 0.03 | 2.76 | 0.50 | 3.31E-08 | 55.8 | 0.1043 | 0.597 | rs62188582 | rs62188582 | TRUE | 0.97 |

We found a significant association between the 3’ UTR region of the *CHST9* gene and decreased motor symptom severity (Hoehn and Yahr meta-analysis, n = 7,053, 11 cohorts), as the G allele of the rs162633 variant was associated with lower H&Y stage (chr18:26909098:G>A, G effect allele frequency [EAF] = 0.19; β = −0.075, SE = 0.013, P = 1.49 × 10⁻⁸). There was no evidence of between-study heterogeneity (I² = 0%, *P*het = 0.47), and other significant variants were found in LD around rs162633, supporting this finding (Figure 1).

**Figure 1.**
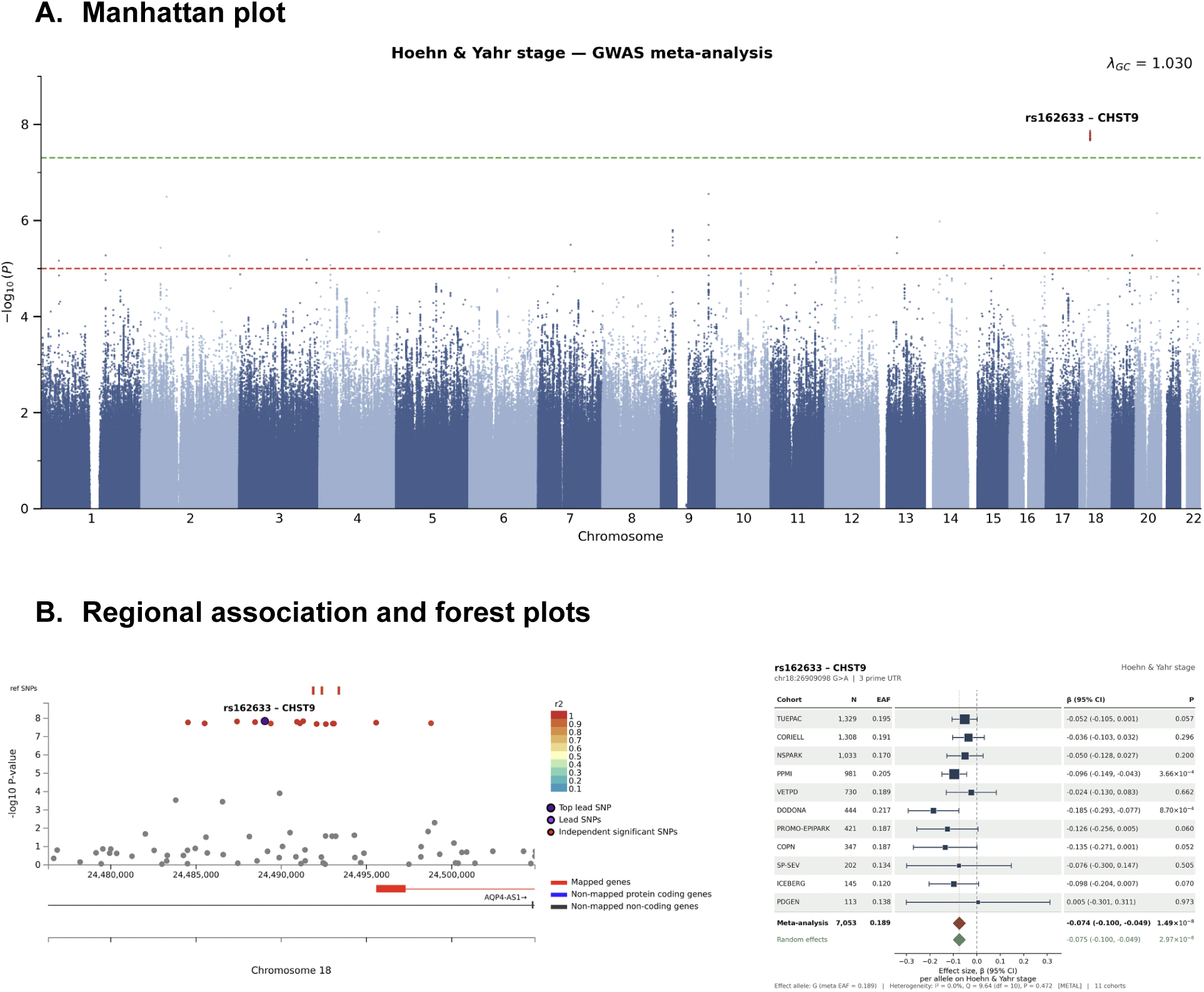
Hoehn and Yahr GLM results, including (A) GWAS meta-analysis Manhattan Plot, (B) Regional association and forest plots for significant variant(s)

Further, we identified a significant association between baseline cognitive impairment as measured by the MMSE and four low-frequency variants (n = 1,643, 3 cohorts): rs78432882 (chr3:166668485:C>T; downstream of *RN7SKP298*; EAF = 0.010; β = −2.33, SE = 0.40, *P* = 4.33 × 10⁻⁹), rs148177109 (chr1:18585228:C>T; intergenic; EAF = 0.035; β = −1.23, SE = 0.21, *P* = 9.13 × 10⁻⁹), rs1006702 (chr17:50962107:T>G; downstream of *SPAG9*; EAF = 0.012; β = −2.29, SE = 0.41, *P* = 2.26 × 10⁻⁸) and rs147058547 (chr4:166710888:T>C; intergenic; EAF = 0.010; β = −2.65, SE = 0.48, *P* = 2.48 × 10⁻⁸). No significant evidence of heterogeneity was found, although rs78432882 showed moderate heterogeneity (I² = 61.4%, *P*het = 0.075). Regional association plots showed limited LD support for most signals, with the strongest evidence for rs78432882 (Figure 2).

**Figure 2.**
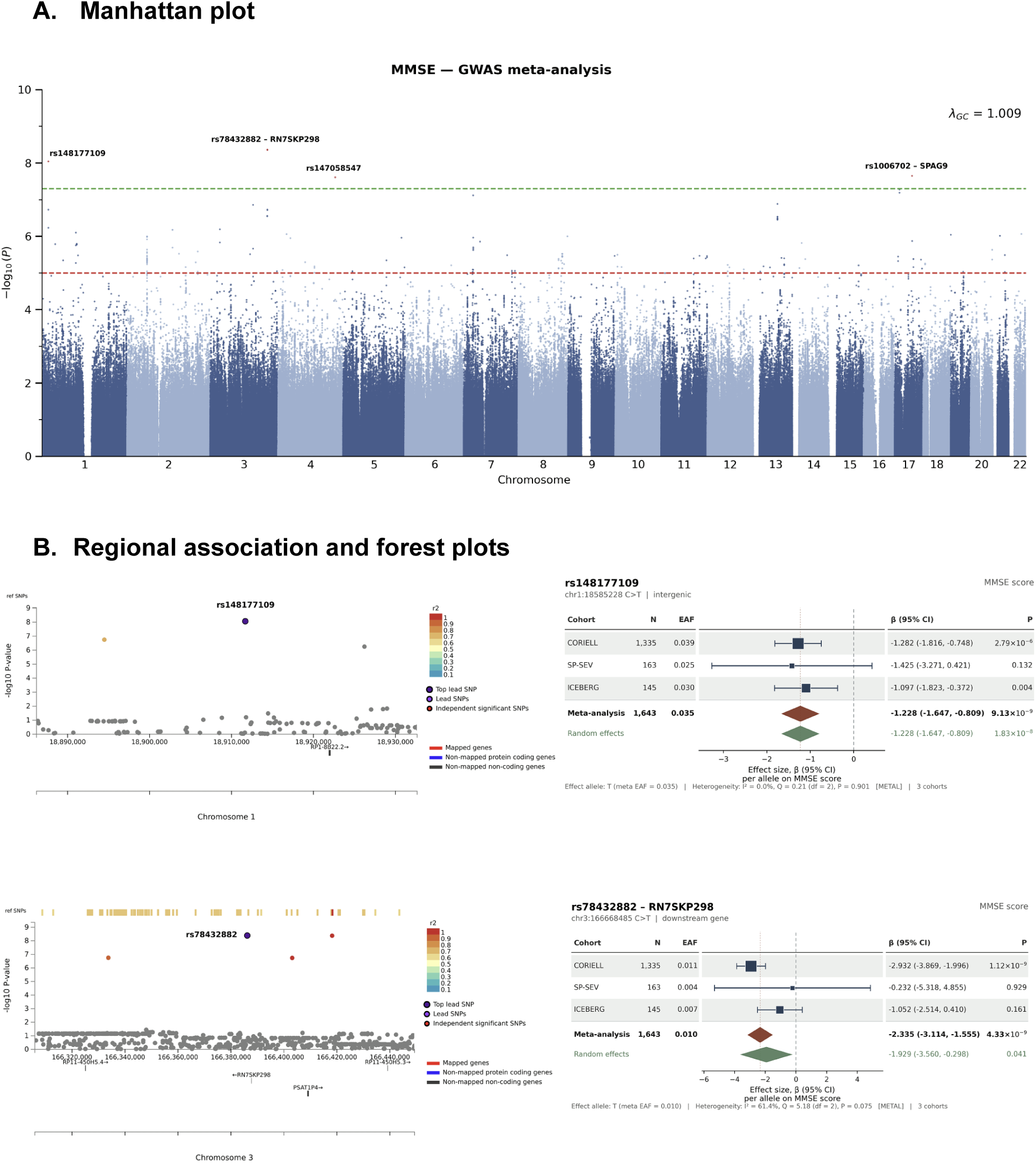
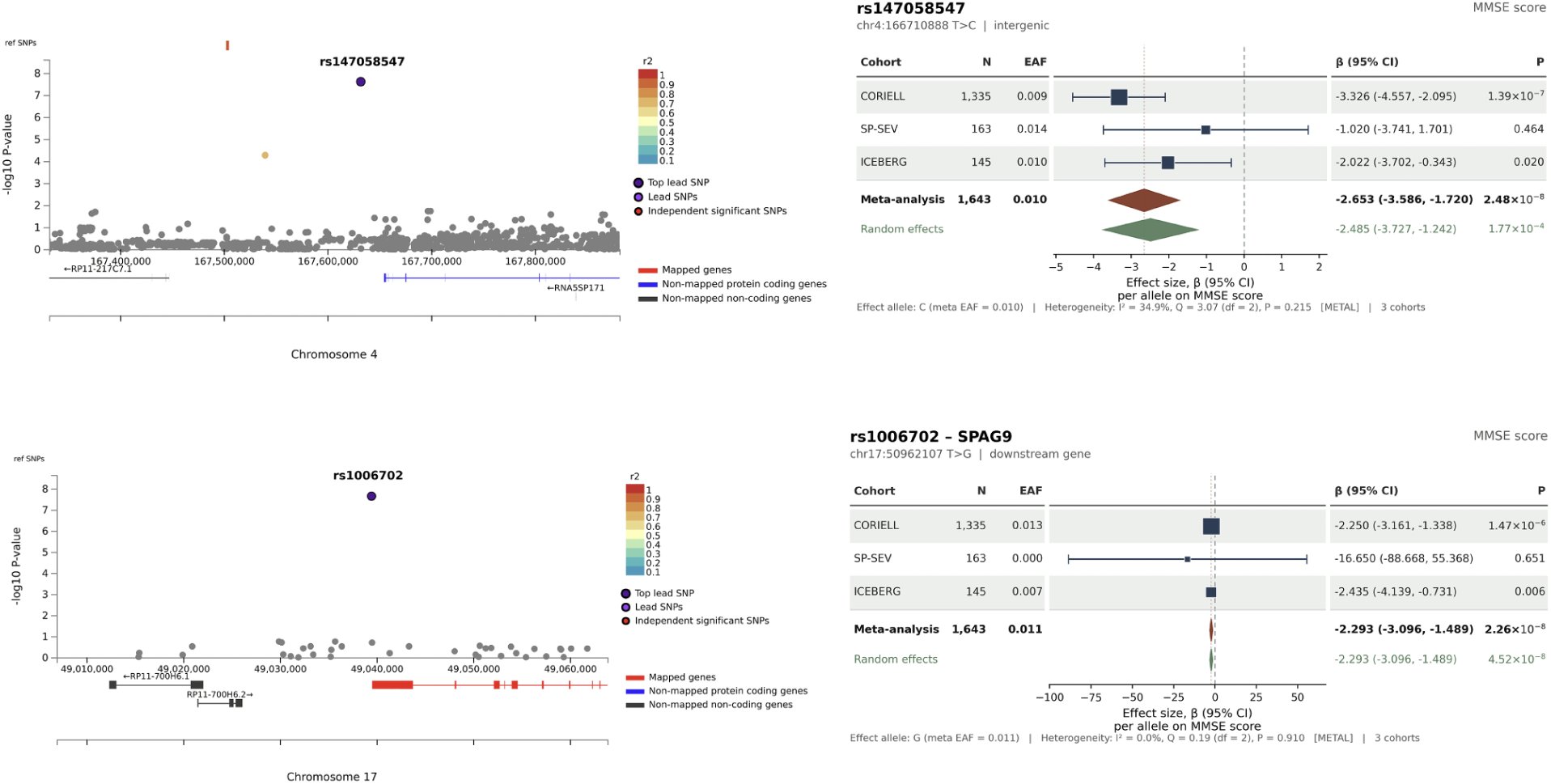
MMSE GLM results, including (A) GWAS meta-analysis Manhattan Plot, (B) Regional association and forest plots for significant variant(s)

Additionally, we found a significant association between more severe non-motor features of PD (MDS-UPDRS Part I meta-analysis, n = 2,039, 3 cohorts) and the rs566821502-T allele (chr19:53515658:C>T; downstream of *ZNF331*; EAF = 0.012) (β = 5.27, SE = 0.89, *P* = 3.02 × 10⁻⁹; I² = 40.3%) (Figure 3). Finally, the MDS-UPDRS Part II meta-analysis (n = 2,058, 3 cohorts) identified rs62188582 (chr2:239253363:T>C, intronic variant in *HDAC4*; EAF = 0.032) to be associated with higher scores (β = 2.76, SE = 0.50, *P* = 3.31 × 10⁻⁸; I² = 55.8%, *P*het = 0.10) (Figure 4), indicating greater impairment in motor activities of daily living. Both variants lack a supporting LD structure, although forest plots show a consistent direction of effect.

**Figure 3.**
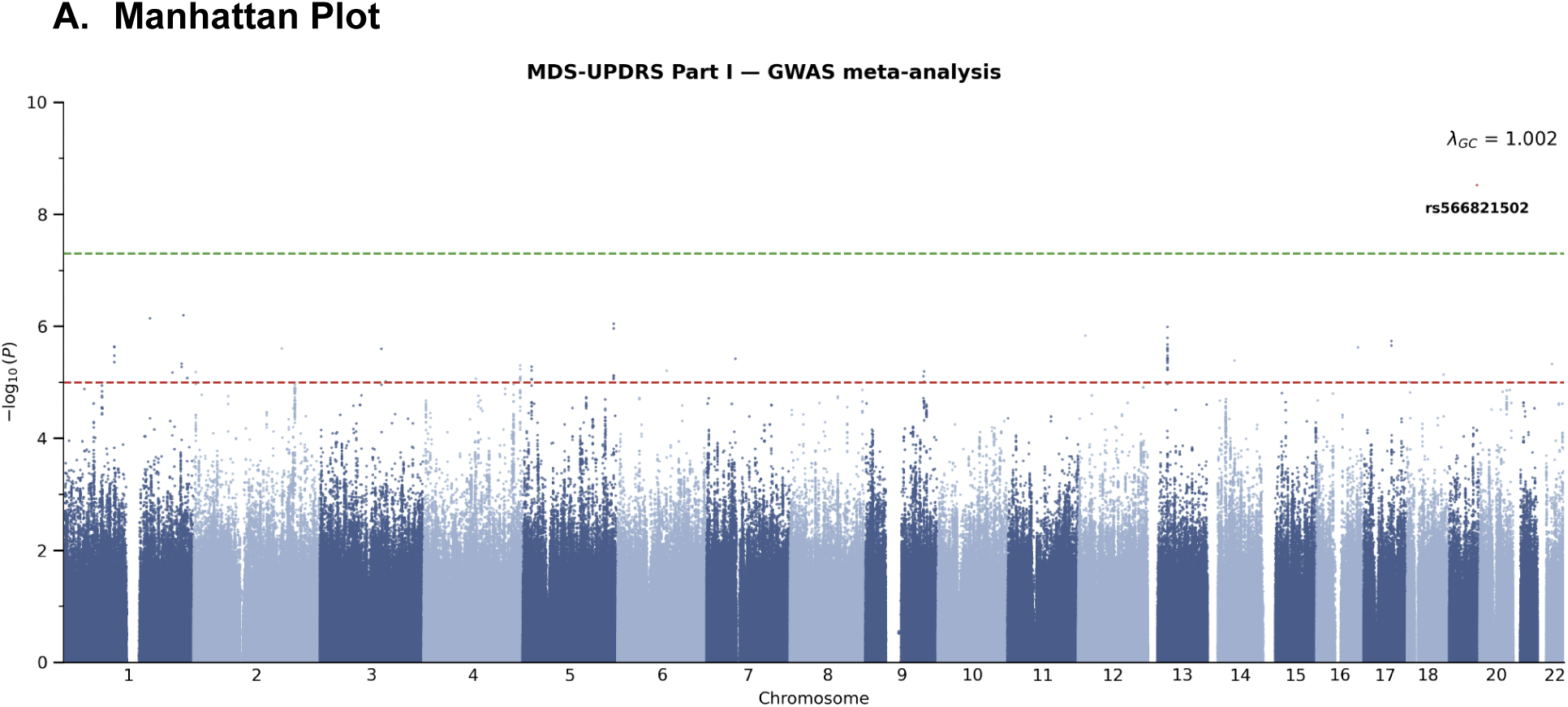
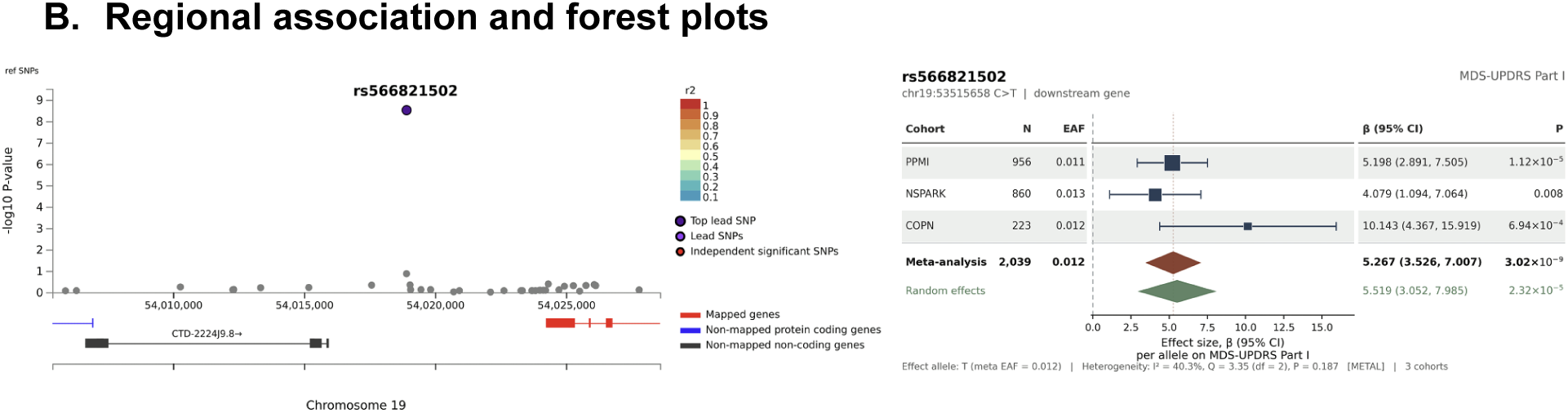
MDS-UPDRS part I GLM results, including (A) GWAS meta-analysis Manhattan Plot, (B) Regional association and forest plots for significant variant(s)

**Figure 4.**
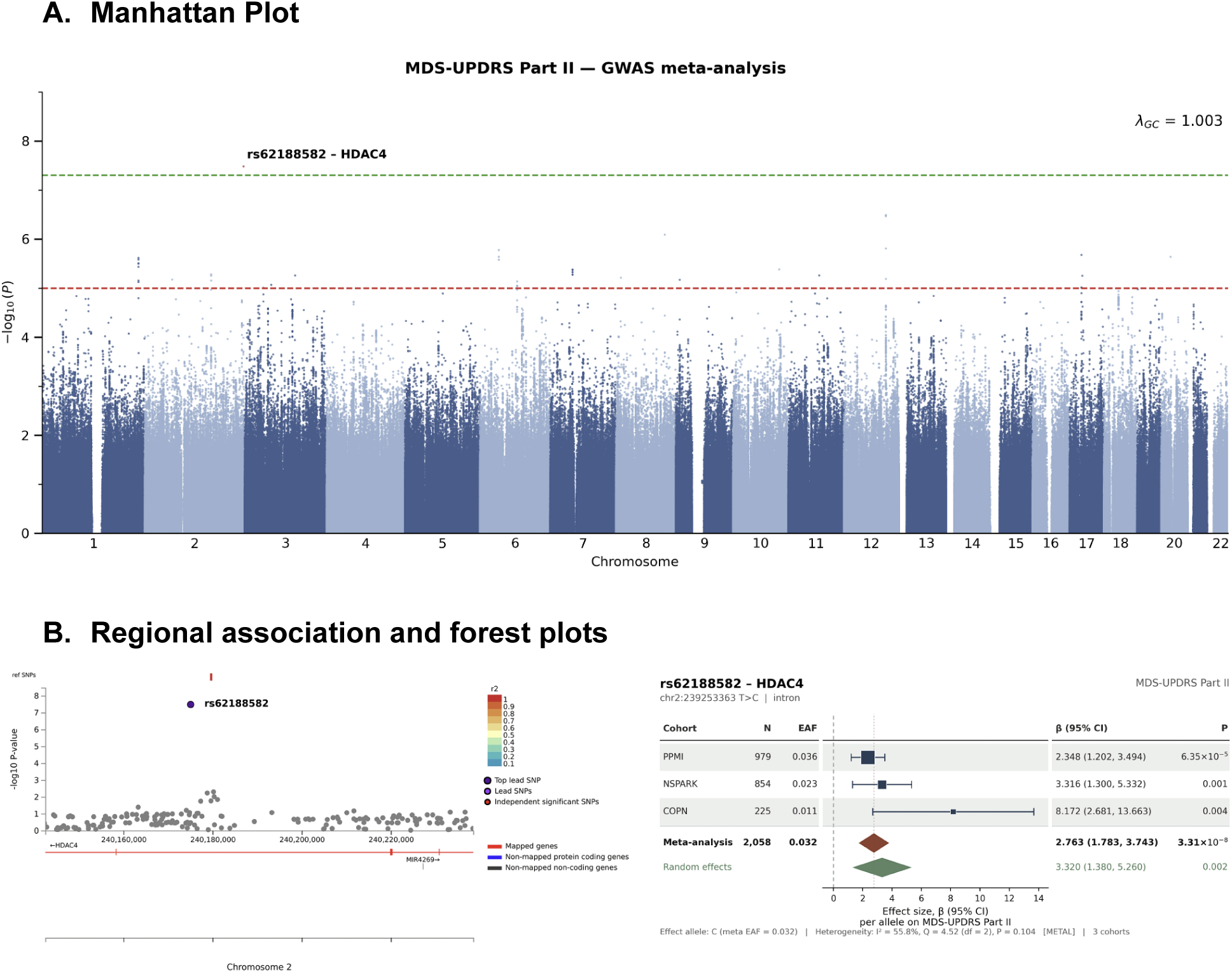
MDS-UPDRS part II GLM results, including (A) GWAS meta-analysis Manhattan Plot, (B) Regional association and forest plots for significant variant(s)

All seven loci represent novel associations, without previously reported genome-wide associations for these traits. No other significant loci were found for the remaining clinical outcomes. All nominal associations and corresponding Manhattan plots are provided in the Supplementary Material (Supplementary Table S2, Supplementary Figure S6). *In silico* annotation using Ensembl VEP indicated that none of the lead variants was coding or predicted to be deleterious or to affect splicing, with the highest CADD PHRED score observed for the MMSE-associated variant rs1006702 (CADD PHRED = 16.06) (Table 2). Additionally, MAGMA gene-property analysis of GTEx v8 expression comparing 54 specific tissue types found that genes associated with MDS-UPDRS Part II were enriched for expression in EBV-transformed lymphocytes (β = 0.016, SE = 0.005, p = 5.14 × 10⁻⁴), providing a weak link between immune-related cells and motor disability in activities of daily living (Supplementary Figure S4).

### Large-scale longitudinal meta-analysis of European Parkinson’s disease patients reveals variants associated with motor decline and loss of independence

To assess the effects of genetic variants on PD progression as measured by the SEADL scale, we used *proGWAS* to perform longitudinal linear mixed-effects model (LMM) GWAS using the GALLOP framework, as well as Cox proportional hazards (CoxPH) survival analysis. SEADL was analysed on its native 0–100 scale, with lower scores indicating greater disability. Time was modelled in days since baseline, although effect estimates are reported below as SEADL points per year per effect allele. For the time-to-event survival analysis, the event was defined as the first occurrence of a SEADL score < 80%. All analysed samples (n = 1,223) were from two cohorts within the GP2 dataset, with at least 3 visits with a recorded SEADL score. Fixed-effects inverse-variance-weighted meta-analysis was performed on per-cohort GWAS results, followed by FUMA annotation to identify independent genomic risk loci. We identified 15 genomic risk loci that reach genome-wide significance (p < 5 × 10⁻⁸), while all other nominal associations are listed in Supplementary Table S2.

The longitudinal LMM-GALLOP meta-analysis (n = 954, 2 cohorts) identified 12 genomic risk loci that reached genome-wide significance (Table 3). At all twelve loci, the minor allele was associated with faster functional decline and loss of independence, with per-allele effects ranging from 1.0 to 2.2 SEADL points/year. The strongest signal was an upstream variant at *MEPE* (chr4:87828329:A>G, rs75926752, G EAF = 0.022; β = −1.46 points/year, SE = 0.22, P = 8.72 × 10⁻¹²). This locus showed four additional independent SNPs (rs115427550, rs72554043, rs76072385, rs115649611) based on FUMA LD-based clumping (r² < 0.6). However, the two contributing cohorts showed opposing directions of effect at this locus and substantial heterogeneity (I² = 61.4%, *P*het = 0.11). Additionally, an intronic low-frequency variant in *SNCA* was associated with faster SEADL decline (chr4:89731868:A>C, rs80001943, C EAF = 0.021; β = −1.57 points/year, SE = 0.26, P = 3.52 × 10⁻¹¹; I² = 0%, *P*het = 0.70). FUMA LD-based clumping identified one further independent significant variant at this locus (chr4:89889523:C>G, rs145554255, G EAF = 0.011; β = -1.50 points/year, SE = 0.22, P = 4.571 × 10-^11^) (Figure 5), and this variant has not been previously reported in PD GWAS. There were two further signals within an 775,418bp window of this *SNCA* locus: a *FAM13A* variant (rs79546644, β = −1.53, P = 2.90 × 10⁻⁹) and a non-coding transcript variant (rs80079484, β = −1.02, P = 8.54 × 10⁻⁹). These four genomic risk loci were checked for linkage disequilibrium with four known common *SNCA* variants (rs356182, rs763443, rs7681154 and rs2870004)^35,36^, but no such association was found (Supplementary Figure S5). However, all four variants were in high D’ with each other, suggesting they potentially share a common haplotype background, though low r² values indicate they do not tag one another. Further loci included *PLAC8* (rs150340372, β = −1.90, P = 4.02 × 10⁻¹⁰), *LINC01755* (rs92449, β = −1.72, P = 3.37 × 10⁻⁹), *LRP1* (rs1800158, β = −1.17, P = 8.26 × 10⁻⁹), *SLC35F4* (rs17093366, β = −2.19, P = 1.01 × 10⁻⁸), a 5′ UTR variant in *RIMKLB* (rs116782838, β = −1.06, P = 1.35 × 10⁻⁸), *LINC01440* (rs150528, β = −1.35, P = 3.22 × 10⁻⁸), and intergenic variants on chromosomes 1 and 21 (rs112596280, β = −1.53, P = 7.61 × 10⁻⁹; rs74503696, β = −1.79, P = 8.20 × 10⁻⁹) (Figure 5). All lead variants were low-frequency (EAF 1.1–3.7%, corresponding to approximately 20–70 minor allele copies in the combined sample). Given the large estimated effects relative to allele counts, replication in independent cohorts is required.

**Figure 5.**
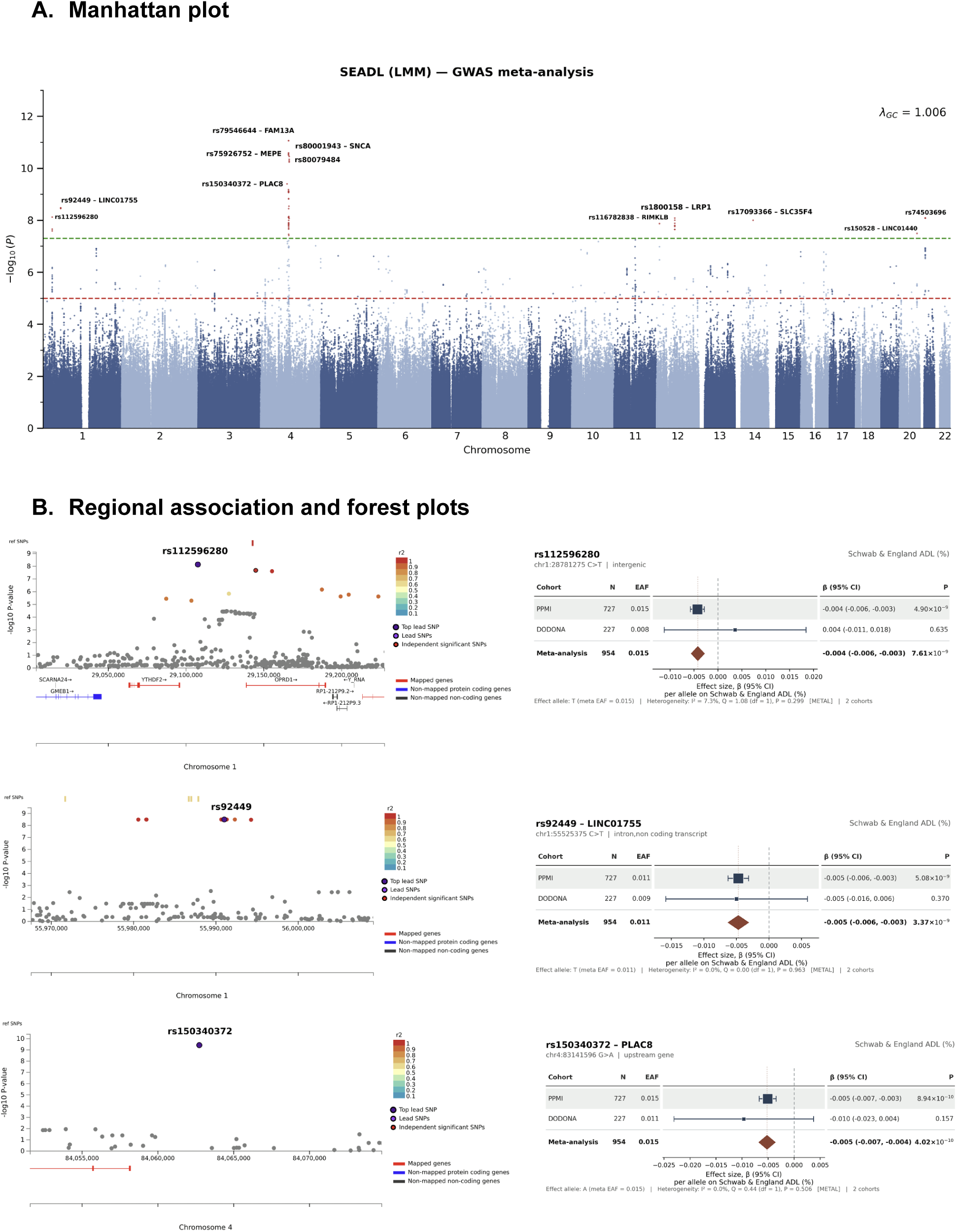
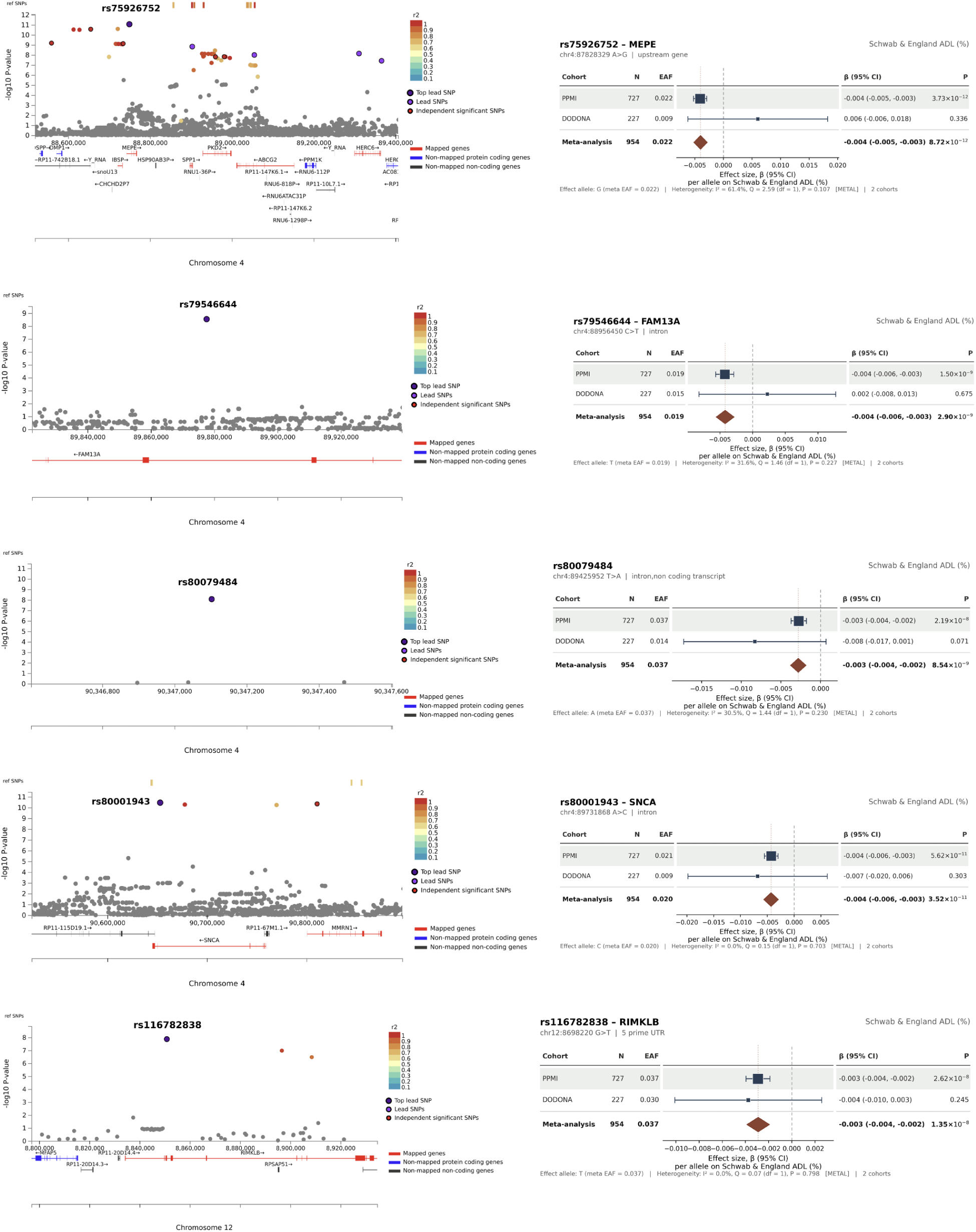
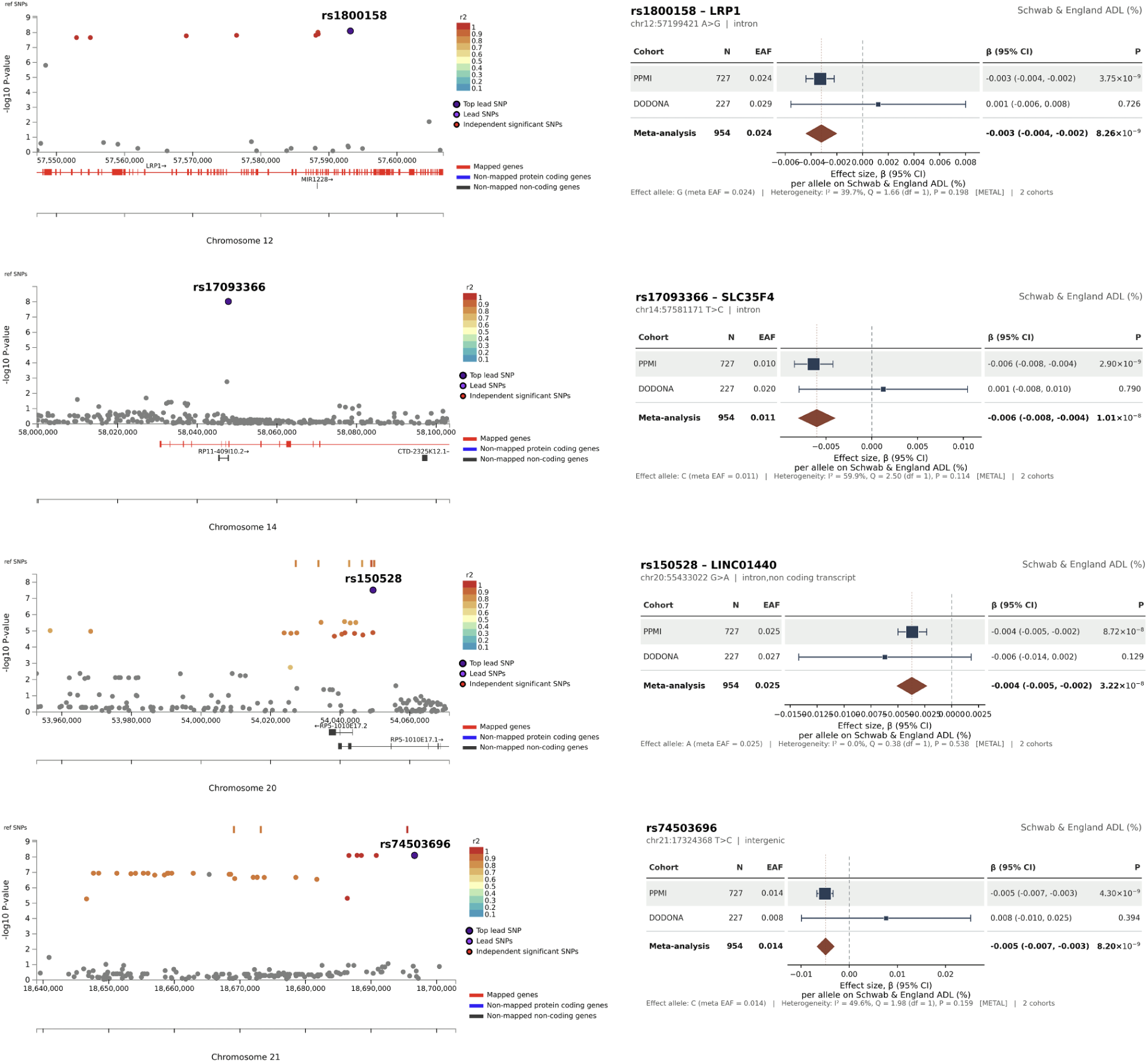
SEADL longitudinal LMM-GALLOP results, including (A) GWAS meta-analysis Manhattan Plot, (B) Regional association and forest plots for significant variant(s)

**Table 3.** Genome-wide significant loci in proGWAS meta-analysis of longitudinal SEADL LMM-GALLOP data. Total sample size for this study was n = 954. Summary statistics are reported for the loci reaching (P < 5 × 10⁻8) in the fixed-effects inverse-variance-weighted meta-analysis across all datasets. SNP, single nucleotide polymorphism identifier (CHR:BP:REF:ALT, GRCh38); rsID, reference SNP identifier. Annotations for the nearest gene, consequence, protein position and amino-acid change are taken from Ensembl VEP. CHR, chromosome; BP, base pair position; REF, Reference allele; ALT, Alternative allele; EAF, Effect allele frequency. Effect estimates (BETA) and Standard error (SE) are reported with respect to the effect allele and are reported as SEADL points per year. Heterogeneity across contributing studies was assessed using the I² statistic: HetISq, percentage of total variation due to between-study heterogeneity; HetPVal, p-value for HetISq score. IndSigSNPs, rsIDs of independent significant SNPs taken from FUMA (P < 5 × 10⁻⁸; r² < 0.6); LeadSNPs, rsIDs of lead SNPs (independent significant SNPs at r² < 0.1) taken from FUMA.

| **Clinical Scale** | **SNP** | **rsID** | **Nearest Gene** | **Consequence** | **CHR** | **BP** | **REF** | **ALT** | **Effect Allele** | **EAF** | **BETA (points/year)** | **SE (points/year)** | **P-value** | **HetISq** | **HetPVal** | **CADD_PHRED** | **IndSigSNPs** | **LeadSNPs** | **IMPUTED** | **Imputation Quality (R2)** |
|---|---|---|---|---|---|---|---|---|---|---|---|---|---|---|---|---|---|---|---|---|
| SEADL_LMM | chr4:87828329:A:G | rs75926752 | *MEPE* | upstream_gene_variant | chr4 | 87828329 | A | G | G | 0.022 | -1.46 | 0.22 | 8.72E-12 | 61.4 | 0.1075 | 5.908 | rs75926752;rs180900344;rs116308044;rs17013189;rs115427550;rs7674673;rs150427056;rs72554043;rs76072385;rs115649611 | rs75926752;rs115427550;rs72554043;rs76072385;rs115649611 | TRUE | 1.00 |
| SEADL_LMM | chr4:89731868:A:C | rs80001943 | *SNCA* | intron_variant | chr4 | 89731868 | A | C | C | 0.020 | -1.5695 | 0.26 | 3.52E-11 | 0 | 0.7027 | 3.09 | rs80001943;rs145554255 | rs80001943 | TRUE | 0.97 |
| SEADL_LMM | chr4:83141596:G:A | rs150340372 | *PLAC8* | upstream_gene_variant | chr4 | 83141596 | G | A | A | 0.015 | -1.898 | 0.29 | 4.02E-10 | 0 | 0.5061 | 1.033 | rs150340372 | rs150340372 | TRUE | 0.82 |
| SEADL_LMM | chr4:88956450:C:T | rs79546644 | *FAM13A* | intron_variant | chr4 | 88956450 | C | T | T | 0.019 | -1.533 | 0.26 | 2.90E-09 | 31.6 | 0.2268 | 0.415 | rs79546644 | rs79546644 | TRUE | 0.78 |
| SEADL_LMM | chr1:55525375:C:T | rs92449 | *LINC01755* | intron_variant,non_coding_transcript_variant | chr1 | 55525375 | C | T | T | 0.011 | -1.7155 | 0.29 | 3.37E-09 | 0 | 0.9629 | 3.849 | rs92449 | rs92449 | TRUE | 0.99 |
| SEADL_LMM | chr1:28781275:C:T | rs112596280 |  | intergenic_variant | chr1 | 28781275 | C | T | T | 0.0153 | -1.533 | 0.26 | 7.61E-09 | 7.3 | 0.299 | 7.418 | rs112596280;rs111387451 | rs112596280 | TRUE | 0.94 |
| SEADL_LMM | chr21:17324368:T:C | rs74503696 |  | intergenic_variant | chr21 | 17324368 | T | C | C | 0.0142 | -1.7885 | 0.33 | 8.20E-09 | 49.6 | 0.1591 | 4.653 | rs74503696 | rs74503696 | TRUE | 0.81 |
| SEADL_LMM | chr12:57199421:A:G | rs1800158 | *LRP1* | intron_variant | chr12 | 57199421 | A | G | G | 0.0245 | -1.168 | 0.22 | 8.26E-09 | 39.7 | 0.198 | 0.154 | rs1800158 | rs1800158 | TRUE | 0.98 |
| SEADL_LMM | chr4:89425952:T:A | rs80079484 |  | intron_variant,non_coding_transcript_variant | chr4 | 89425952 | T | A | A | 0.0366 | -1.022 | 0.18 | 8.54E-09 | 30.5 | 0.2303 | 0.194 | rs80079484 | rs80079484 | TRUE | 0.96 |
| SEADL_LMM | chr14:57581171:T:C | rs17093366 | *SLC35F4* | intron_variant | chr14 | 57581171 | T | C | C | 0.0107 | -2.19 | 0.37 | 1.01E-08 | 59.9 | 0.1142 | 0.001 | rs17093366 |  | TRUE | 0.86 |
| SEADL_LMM | chr12:8698220:G:T | rs116782838 | *RIMKLB* | 5_prime_UTR_variant | chr12 | 8698220 | G | T | T | 0.0372 | -1.0585 | 0.18 | 1.35E-08 | 0 | 0.7982 | 14.39 | rs116782838 | rs116782838 | TRUE | 0.91 |
| SEADL_LMM | chr20:55433022:G:A | rs150528 | *LINC01440* | intron_variant,non_coding_transcript_variant | chr20 | 55433022 | G | A | A | 0.0249 | -1.3505 | 0.26 | 3.22E-08 | 0 | 0.5384 | 2.132 | rs150528 | rs150528 | TRUE | 0.84 |

We also performed a CoxPH survival meta-analysis (n = 1,444, 2 cohorts) and identified three genome-wide significant loci associated with an increased hazard of reaching SEADL < 80% (Table 4). The strongest signal was observed for the rs140634476 variant in the 3’ UTR region of the *SYT5* (chr19:55172556:G>A, A EAF = 0.012; HR (95% CI) = 8.84 (4.26–18.33), P = 4.79 × 10⁻⁹), with no evidence of heterogeneity (I² = 0%, P*het* = 0.56). The second strongest signal, which had the highest HR, came from an intronic *CNOT6L* variant (chr4:77735567:A>G, rs149529629, G EAF = 0.006; HR (95% CI) = 12.13 (5.03–29.25), P = 2.74 × 10⁻⁸; I² = 0%, *P*het = 0.34), and the third from a variant downstream of *NOSIP* (chr19>49550243:G:A, rs118164399, A EAF = 0.025; HR (95% CI) = 4.88 (2.77–8.58), P = 3.84 × 10⁻⁸; I² = 38.5%, *P*het = 0.20) (Figure 6). No secondary signals were identified at any of these significant loci, and the low variant frequencies, along with wide CIs, suggest these findings may be imprecise and require independent replication.

**Figure 6.**
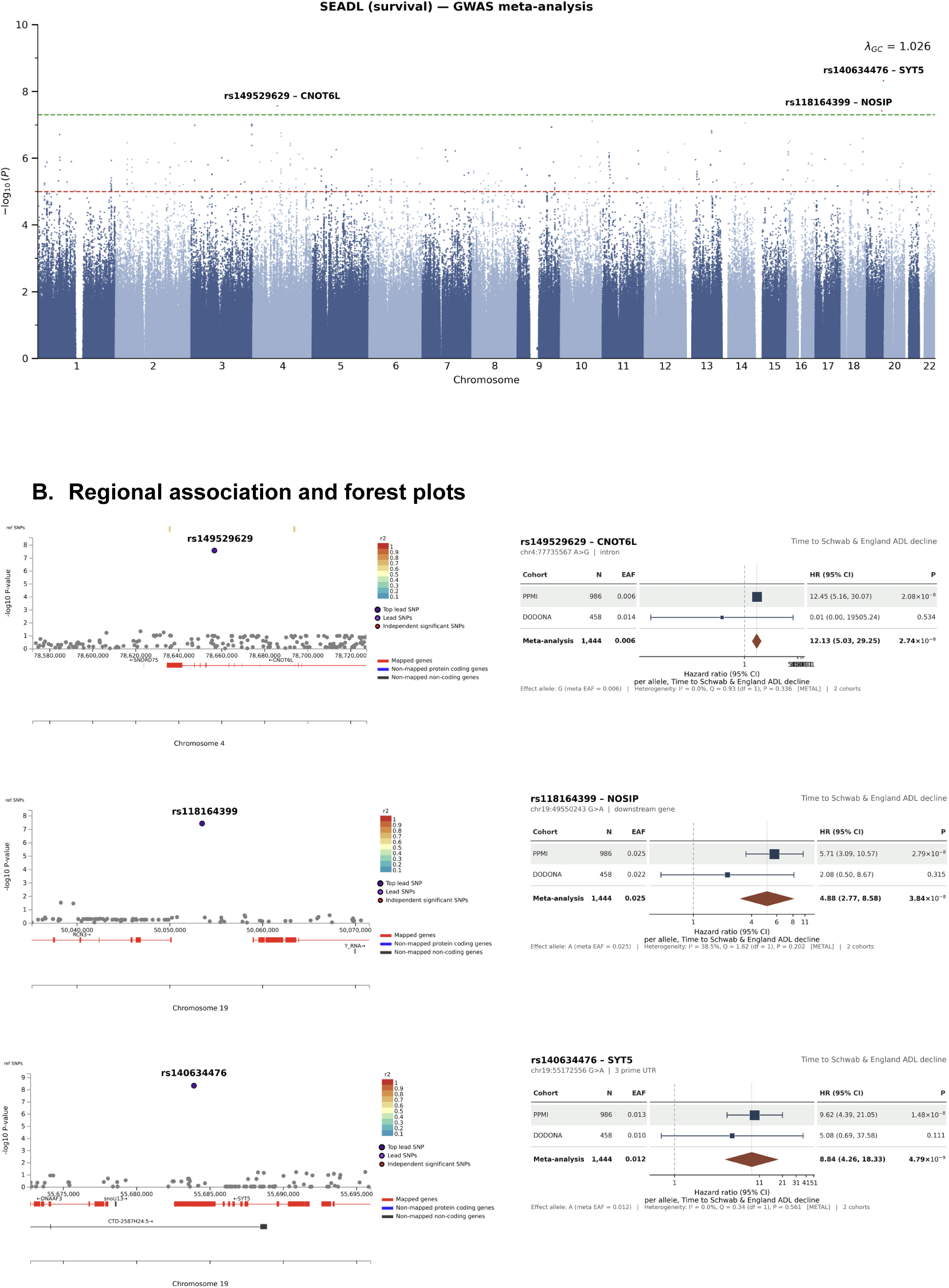
SEADL longitudinal survival CoxPH results, including (A) GWAS meta-analysis Manhattan Plot, (B) Regional association and forest plots for significant variant(s)

**Table 4.** Genome-wide significant loci in proGWAS meta-analysis of longitudinal SEADL CoxPH data. Total sample size for this study was n = 1,444. Summary statistics are reported for the loci reaching (P < 5 × 10⁻8) in the fixed-effects inverse-variance-weighted meta-analysis across all datasets. SNP, single nucleotide polymorphism identifier (CHR:BP:REF:ALT, GRCh38); rsID, reference SNP identifier. Annotations for the nearest gene, consequence, protein position and amino-acid change are taken from Ensembl VEP. CHR, chromosome; BP, base pair position; REF, Reference allele; ALT, Alternative allele; EAF, Effect allele frequency. Effect estimates (BETA) and Standard error (SE) are reported with respect to the effect allele. HR (95% CI), Hazard Ratio and 95% Confidence Interval. Heterogeneity across contributing studies was assessed using the I² statistic: HetISq, percentage of total variation due to between-study heterogeneity; HetPVal, p-value for HetISq score. IndSigSNPs, rsIDs of independent significant SNPs taken from FUMA (P < 5 × 10⁻⁸; r² < 0.6); LeadSNPs, rsIDs of lead SNPs (independent significant SNPs at r² < 0.1) taken from FUMA.

| **Phenotype** | **SNP** | **rsID** | **Nearest Gene** | **Consequence** | **CHR** | **BP** | **REF** | **ALT** | **Effect Allele** | **EAF** | **BETA** | **SE** | **HR (95% CI)** | **P-value** | **HetISq** | **HetPVal** | **CADD_PHRED** | **IndSigSNPs** | **LeadSNPs** | **IMPUTED** | **Imputation Quality (R2)** |
|---|---|---|---|---|---|---|---|---|---|---|---|---|---|---|---|---|---|---|---|---|---|
| SEADL_SURV | chr19:55172556:G:A | rs140634476 | *SYT5* | 3_prime_UTR_variant | chr19 | 55172556 | G | A | A | 0.01 | 2.18 | 0.3722 | 8.84 (4.26–18.33) | 4.79E-09 | 0 | 0.5606 | 5.144 | rs140634476 | rs140634476 | TRUE | 0.82 |
| SEADL_SURV | chr4:77735567:A:G | rs149529629 | *CNOT6L* | intron_variant | chr4 | 77735567 | A | G | G | 0.01 | 2.50 | 0.4491 | 12.13 (5.03–29.25) | 2.74E-08 | 0 | 0.3361 | 16.66 | rs149529629 | rs149529629 | TRUE | 0.92 |
| SEADL_SURV | chr19:49550243:G:A | rs118164399 | *NOSIP* | downstream_gene_variant | chr19 | 49550243 | G | A | A | 0.02 | 1.58 | 0.2882 | 4.88 (2.77–8.58) | 3.84E-08 | 38.5 | 0.2023 | 4.462 | rs118164399 | rs118164399 | TRUE | 0.87 |

We performed cis-eQTL annotation and identified three associations with SEADL LMM-GALLOP genomic risk loci. The chromosome 12 *LRP1* rs1800158 lead SNP was a cis-eQTL for *NDUFA4L2* in the caudate (Basal Ganglia) and for *CTDSP2* in the cortex, according to MetaBrain and GTEx v10 sources, respectively. The chromosome 1 rs112596280 variant was a cis-eQTL for *EYA3* in the cerebellar hemisphere (GTEx v10) and for *PHACTR4* in whole blood (GTEx v10) and cortex (MetaBrain). We also identified one CoxPH genomic risk locus association, as the chromosome 19 rs118164399 variant was a cis-eQTL for *ALDH16A1* in the cortex according to MetaBrain (Supplementary Table S4).

### Overlap of clinical trait GWAS with existing GWAS

A previous GP2 PD case-control GWAS, using only samples of European ancestry, identified 157 independent association signals at 134 PD risk loci^4^. Additionally, 15 independent genome-wide significant hits were selected from previous PD severity or progression studies^9–11,15^. Here, we explore the effect of these 172 risk variants in each of the 9 clinical outcomes, including GLM (9 outcomes) and longitudinal SEADL LMM-GALLOP and CoxPH. After adjusting for Bonferroni multiple testing correction (P*adj* = 0.05/172 = 2.91 × 10⁻^4^), no case-control or previously nominated risk variants were associated with disease progression (Supplementary Table 6). The variant with the lowest p-value for any of the 9 clinical outcomes was rs1867598 within an intron of the *ELOVL7* gene, which was nominally associated with a lower Hoehn and Yahr score (chr5:60842132:A>G; β = -0.0592, SE = 0.0162, P = 2.509 × 10⁻^4^, Padj = 0.43). Similarly, no variants from the previous PD severity or progression GWAS were associated with any of the 9 clinical outcomes after adjusting for Bonferroni multiple testing correction (Supplementary Table 7). The variant with the lowest p-value was rs382940, an intronc variant in the *SLC44A1* gene, which was nominally associated with a higher RBD-SQ score (β = 0.61, SE = 0.2379, P = 0.01034, Padj = 19.56) and lower UPDRS part II score (β = 0.7471, SE = 0.3046, P = 0.01419, Padj = 26.85). In a previous GWAS, this variant was associated with faster time to reaching Hoehn and Yahr stage 3 or higher^15^.

### *proGWAS* performance

We measured the time and compute used by *proGWAS* using Google Cloud Batch when analysing imputed genotype data from 11,881 European-ancestry individuals. A full run without any cached data for UPDRS part I (N = 2,039, 6,676,607 variants tested) took 3.27 h of wall-clock time and 2.58 CPU-hours, and no single task used more than 8.03 GB of memory. Since this first run creates a genetic cache for all 11,881 samples, this can be reused by subsequent analyses. For example, when the same analysis was repeated with Nextflow’s “-resume” flag, which reuses the cached results of the previous run, all 111 tasks were retrieved from the cache and the run finished in 0.08 h. Without the “-resume” flag, only the persistent chromosome-level QC results were reused, which still lowered allocated CPU-hours by 68.4% and wall time by 28.1%. Furthermore, as genetic QC depends on the genotype data and not on the phenotype, analyses of new phenotypes reused it from the cache. Thus, an initial analysis of UPDRS part III (N = 2,604, 6,685,097 variants), which is comparable in sample size and number of variants to UPDRS part I, took 2.5 h of wall-clock time and 1.52 CPU-hours, a 23.5% reduction compared to the full run. In terms of efficiency, reusing the cache reduced allocated CPU-hours per 1M variants per 1,000 samples by 71.4% compared with the full run. Finally, the Hoehn and Yahr GWAS (N = 7,053, 6,692,075 variants), the largest analysis, took 4.17 h of wall-clock time and used 2.83 CPU-hours, which is 27.3% longer than the UPDRS part I run because of its larger size, but its normalised CPU-hours were 81.0% lower (Table 5). In summary, *proGWAS* was able to run genetic QC on 11,881 samples and perform the UPDRS part I GWAS using 2.58 CPU-hours, and subsequent UPDRS part III and Hoehn and Yahr GWAS runs on the cached genetic data used 71% and 81% fewer CPU-hours per 1M variants per 1,000 samples, respectively.

**Table 5.**
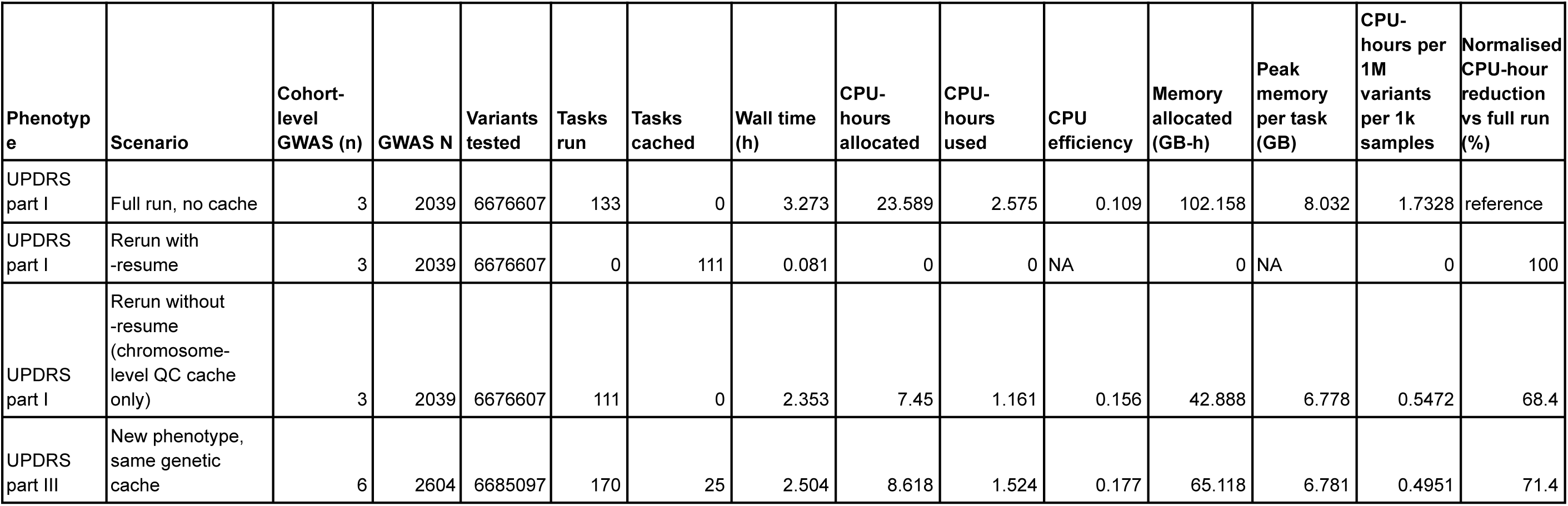
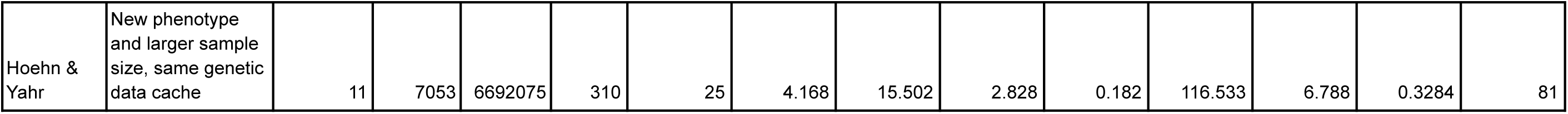
proGWAS test performance metrics. Genetic quality control (QC) was run on 11,881 PD samples of European ancestry on the first run of proGWAS (full run, no cache). The QC’d files can then be used on subsequent analyses to save time and compute resources. GWAS N is summed across cohort-level GWAS; Variants tested is the largest number tested in any one of them. CPU-hours allocated = CPUs reserved x task run time on Google Cloud Batch; CPU-hours used = CPU time actually consumed; CPU efficiency = ratio of CPUs used / CPUs allocated. Cached tasks consume no resources and are excluded. NA: no tasks were run. Normalised CPU-hours = allocated CPU-hours per 1M variants tested per 1k GWAS samples.

## DISCUSSION

PD is a heterogeneous disorder, varying between individuals in motor and cognitive phenotypes and in disease progression^2^. Genetic analysis of quantitative clinical phenotypes offers a way to uncover the biological mechanisms underlying this heterogeneity by linking genes and pathways to clinical presentation. Furthermore, understanding the drivers of disease severity and progression can help identify potential therapeutic targets and inform the development of more personalised, phenotype-specific treatment strategies. Some of the main limitations in performing genetic studies in PD are the lack of clinical data and standardised clinical datasets, as well as heterogeneity across genotyping platforms, imputation methods, and genetic quality control. To mitigate these limitations, we have established a standardised process for clinical data harmonisation and quality control with selected collaborating clinical cohorts in GP2, coupled with standardised genetic data generation and quality control. Another important limitation is the accessibility of genetic analysis, which requires training in using various complex bioinformatics tools, adherence to quality control steps, and prior programming skills. To address this limitation, we have developed the *proGWAS* tool^16^, which enables users to conduct large-scale cross-sectional and longitudinal GWAS in a reproducible and efficient manner, with minimal prior bioinformatics knowledge required.

In this study, we demonstrate and apply the new *proGWAS* tool using the extensive clinical data available in GP2, enabling us to conduct large-scale association analyses between genetic variants in European PD patients and nine clinical scales spanning motor, cognitive, and functional domains across thirteen GP2 cohorts. Across the nine measures, we found seven genome-wide significant associations using cross-sectional baseline data, relating to motor symptoms (H&Y), cognition (MMSE), non-motor features (MDS-UPDRS Part I), and independence in daily living (MDS-UPDRS Part II). We also used SEADL longitudinal data to perform LMM-GALLOP and identified 12 genome-wide significant loci, as well as 3 significant loci when running a CoxPH analysis.

The genome-wide significant signal associated with H&Y stage was rs162633, a common 3′ UTR variant in *CHST9*. The effect allele was associated with lower H&Y stage, suggesting a modest association with less severe motor impairment and functional disability. Although it is a low-frequency variant (1.89% in our cohort, 0.809% gnomAD NFE), the H&Y analysis had the largest sample size (n = 7,053), and rs162633 represents the lead SNV in a locus containing 15 genome-wide significant SNVs, suggesting that these variants may be tagging a single underlying association signal. Moreover, its location in the 3′ UTR could potentially affect post-transcriptional regulation. *CHST9*, which codes for the Carbohydrate Sulfotransferase 9 protein, has not been previously reported to be associated with PD, H&Y, or other motor impairment scales^10,15^, and no *CHST9* variants reached nominal significance in the UPDRS Part III analysis.

The genome-wide significant hit for UPDRS Part II (rs62188582) is an intronic variant in *HDAC4*, a gene involved in chromatin regulation and neuronal function. The C allele was associated with higher UPDRS Part II scores, indicating greater impairment in motor experiences of daily living. Previous experimental studies have implicated *HDAC4* in neurodegenerative processes, providing some biological plausibility for this association^37^. However, rs62188582 showed no strong LD with neighbouring variants, and available functional annotations provided limited evidence for a direct functional effect. Replication and further fine-mapping will therefore be required to determine whether this represents a true causal association. Additionally, this variant did not reach nominal significance in the cross-sectional SEADL analysis, which also measures motor impairment in activities of daily living, despite comparable sample sizes (Supplementary Table S1).

Four genome-wide significant loci were associated with lower MMSE scores, indicating greater baseline cognitive impairment. rs78432882 is located downstream of *RN7SKP298*, a processed pseudogene with no known functional role, while rs1006702 is located downstream of *SPAG9*, a JNK-signalling scaffold protein expressed in the brain. Loss-of-function variants in *SPAG9* result in neurodevelopmental conditions, making it plausibly relevant to neurodegeneration^38^, but with no prior link to PD or cognitive decline. None of the four MMSE-associated variants has been previously reported in association with PD risk or cognitive decline. We also found an association between the rs566821502 variant and higher MDS-UPDRS Part I scores, indicating worse non-motor symptoms, including cognitive impairment, mood, and activities of daily living. Using MDS-UPDRS Part I subscores could elucidate which of these features is driving the signal. The rs566821502 variant is an intronic transcript variant upstream of the *ZNF331* gene, which has not been previously associated with PD risk or cognitive decline. This variant showed no strong LD with neighbouring variants, and functional annotations provided no evidence for a direct functional effect.

In the LMM-GALLOP SEADL longitudinal GWAS, of the 12 genome-wide significant loci associated with faster decline in SEADL scores, one included an intronic variant (rs80001943) in the *SNCA* gene. *SNCA* codes for the presynaptic protein alpha-synuclein. Common variants within this gene have been linked to increased risk of PD^39,40^, and rare missense variants, duplications, or triplications of *SNCA* are well-known causes of autosomal-dominant PD^41–43^.

Regional association analysis identified one further independent significant variant in LD at this locus (rs145554255), and neither variant has been previously reported in PD studies, nor is it in LD with any known common PD variant. Interestingly, we found two additional genome-wide significant loci within a 1Mbp window of this *SNCA* locus: an intronic *FAM13A* variant (rs79546644) and an intronic non-coding transcript variant (rs80079484). However, these were all low-frequency variants (ranging from 1.94% to 3.66%) in a sample of 954 individuals. Given their proximity and high D’, they could belong to the same haplotype, although they are not in LD with each other or with any known PD-risk variant. The strongest genome-wide association signal was rs75926752, an upstream variant of the *MEPE* gene, which encodes the Matrix Extracellular Phosphoglycoprotein and has not been linked to PD or neurodegeneration. Four other lead SNPs were found at this locus, indicating supportive LD structure. The two meta-analysed cohorts showed opposing directions of effect: the largest cohort (PPMI, n=727) showed a strong association with tight 95% CIs, whereas the second cohort (DODONA, n=227) contained only 4 alleles of this variant and showed no significant association, with very wide 95% CIs. The *LRP1* rs1800158 variant also showed supporting LD structure. LRP1 (LDL Receptor Related Protein 1) is a low-density lipoprotein receptor that has been previously found to regulate Aβ efflux, tau uptake, and neuroinflammation. LRP1 is protective against Alzheimer’s disease, as its deficiency worsens clearance, vascular impairment, and neurodegeneration^44,45^. LRP1 mainly regulates monomeric tau uptake, possibly in conjunction with LRRK2^46^. Although no *LRP1* variants have been linked to PD, a study using LRP1 knockout human iPSCs and mouse models showed that LRP1 regulates alpha-synuclein uptake and is an important mediator of alpha-synuclein spread in the brain^47^. Inhibiting LRP1-mediated alpha-synuclein uptake could mitigate neurodegeneration in PD, although it may also exacerbate AD pathology. Other significant loci with supporting LD structures included intronic variants in *LINC01755* (rs92449) and *LINC01440* (rs150528), as well as two intergenic variants on chromosome 1 (rs112596280) and chromosome 21 (rs74503696). These were all low-frequency variants (1.1-2.5%) with no prior associations with PD or neurodegeneration, and in all cases, the signal was driven by the larger PPMI cohort.

We found three genome-wide significant signals associated with an increased hazard ratio of reaching SEADL score < 80% in a time-to-event CoxPH survival analysis. We found significant associations with the rs140634476 variant in the 3’ UTR region of *SYT5*. *SYT5* encodes synaptotagmin-5, a membrane protein that regulates vesicle trafficking and exocytosis in neural, endocrine, and endothelial cells^48^. Although *SYT5* has not been linked to PD, the synaptotagmin *SYT11* has been previously linked to pathological alpha-synuclein aggregation in PD^49,50^. The other associations were the rs149529629 intronic variant in *CNOT6L* and the rs118164399 variant downstream of *NOSIP*, which have not been previously linked to PD or motor independence in activities of daily living. Moreover, the GWAS hits from the SEADL LMM-GALLOP analysis did not overlap with those from the CoxPH analysis.

A limitation of the GP2 dataset is the potential for cohort-level differences in recruitment and documentation of clinical data. We addressed this by running separate GWAS per cohort before meta-analysing the results. This allowed us to assess heterogeneity across cohorts and the extent to which cohort-specific differences may have influenced our results. The lead variants identified for H&Y, MMSE, and UPDRS Part I-II did not correspond to loci previously reported in recent case-control PD risk GWAS^4^, consistent with prior findings that the genetic drivers of PD severity or phenotype are largely distinct from those underlying disease risk. However, these loci also did not overlap with loci previously reported for motor progression or cognitive symptoms in PD or PDD, and we did not replicate signals at *APOE* or other established cognitive-decline loci^9–11,15^. Therefore, replication in non-GP2 cohorts is needed to validate our findings. On the other hand, rather than performing simple high-throughput analysis based on single clinical scale summary scores, an alternative approach could be to use various clinical measures, including clinical scale sub-items, to define the underlying phenotype of interest.

Combining several scales and clinical outcomes could enable more robust association analyses between genes and broader PD phenotypes, such as cognitive impairment, independence, or motor progression.

### Conclusions and future work

Research into the genetic determinants of PD progression has previously been limited by small sample sizes and inconsistent replication across cohorts. Our *proGWAS* pipeline applied to the large-scale GP2 dataset provides a standardised and scalable framework to address this gap. This initial set of analyses focused on individuals of European ancestry and did not include all available cross-sectional and longitudinal scales. Future iterations with larger sample sizes and more diverse populations will improve the generalisability and power. Findings will be replicated in GP2 Release 13, which is anticipated to include approximately 160,000 individuals. GP2 also provides an opportunity to integrate clinical trial data alongside observational cohorts, further expanding the depth and breadth of available clinical phenotyping. Together, these resources enable researchers to identify genetic factors associated with specific clinical manifestations and progression patterns of PD, potentially supporting the development of more personalised therapeutic targets.

## Data Availability

All data produced in the present study are available upon reasonable request to the authors. GP2 data can be accessed through: https://www.amp-pd.org/register-for-amp-pd

## ACKNOWLEDGEMENTS

This project was supported as part of the Global Parkinson’s Genetics Program (GP2) (https://gp2.org), a research program of Aligning Science Across Parkinson’s (ASAP) (https://ror.org/03zj4c476). ASAP is managed by the Coalition for Aligning Science (CAS) (https://ror.org/00rf4ez40). The Michael J. Fox Foundation for Parkinson’s Research (MJFF) (https://ror.org/03arq3225) is the funding and strategic partner. For a complete list of GP2 members, see doi.org/10.5281/zenodo.7904831.

## DATA AVAILABILITY

Data used in the preparation of this article were obtained from the Global Parkinson’s Genetics Program (GP2; https://gp2.org). Specifically, we used Tier 2 data from GP2 Release 12 (https://zenodo.org/records/20932193). GP2 data can be requested through AMP PDRD (https://amp-pd.org). The *proGWAS* tool can be accessed through Zenodo (https://zenodo.org/records/24497164), and usage instructions and updates can be found on the GitHub page (https://github.com/GP2code/progwas-pipeline).

## CODE AVAILABILITY

All code generated for this article and the identifiers for all software programs and packages used are available on GitHub [GitHub pending] and have been assigned a persistent identifier via Zenodo [Zenodo DOI pending]. Usage instructions and updates to the *proGWAS* tool can be accessed via the GitHub page [https://github.com/GP2code/progwas-pipeline].

## SUPPLEMENTARY FIGURES

**Figure S1.**
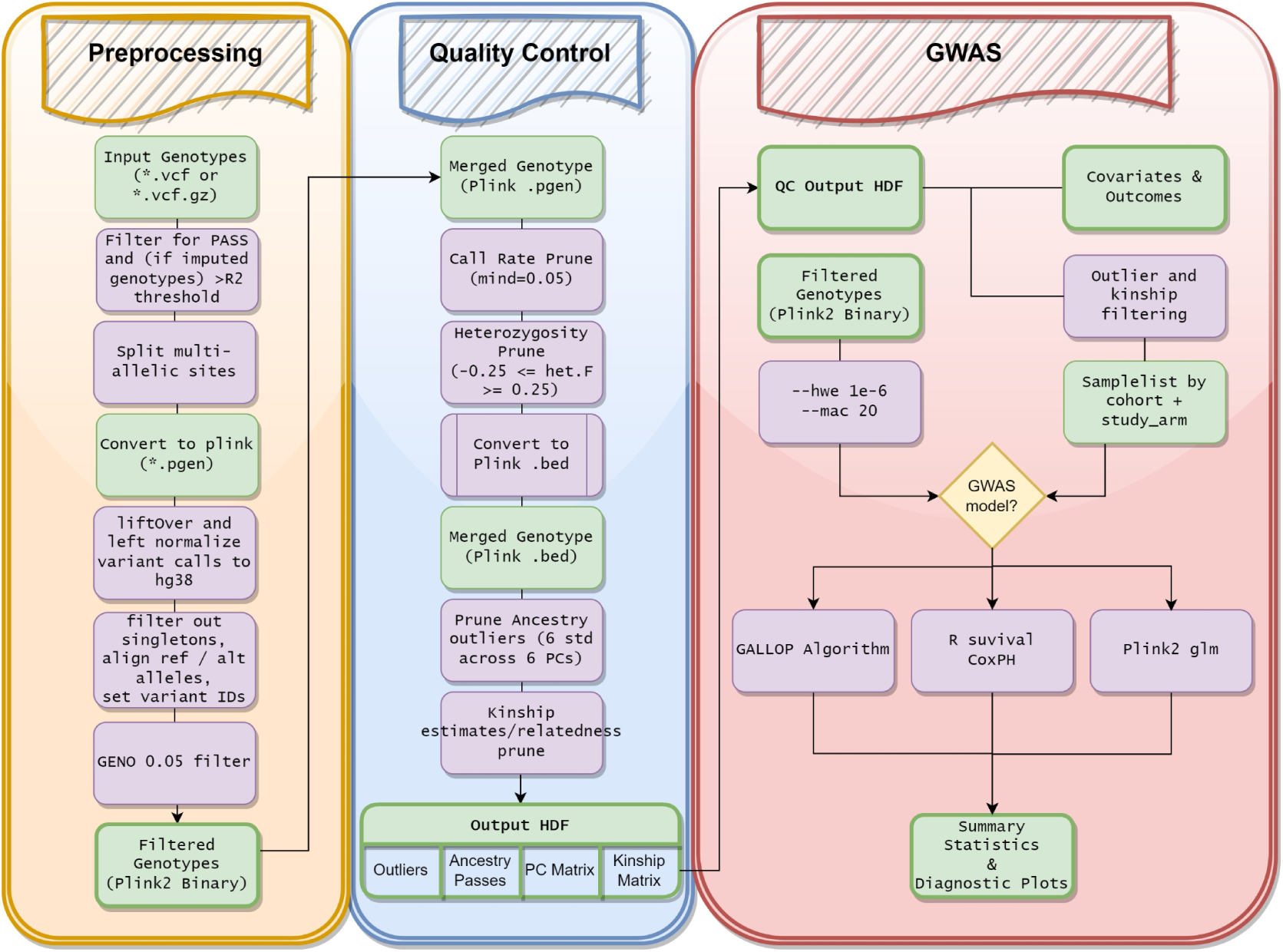
*proGWAS* pipeline schematic overview. The *proGWAS* pipeline implements a pre-processing step, followed by quality control (QC) and then GWAS based on different settings on the QC’d data subset.

**Figure S2.**
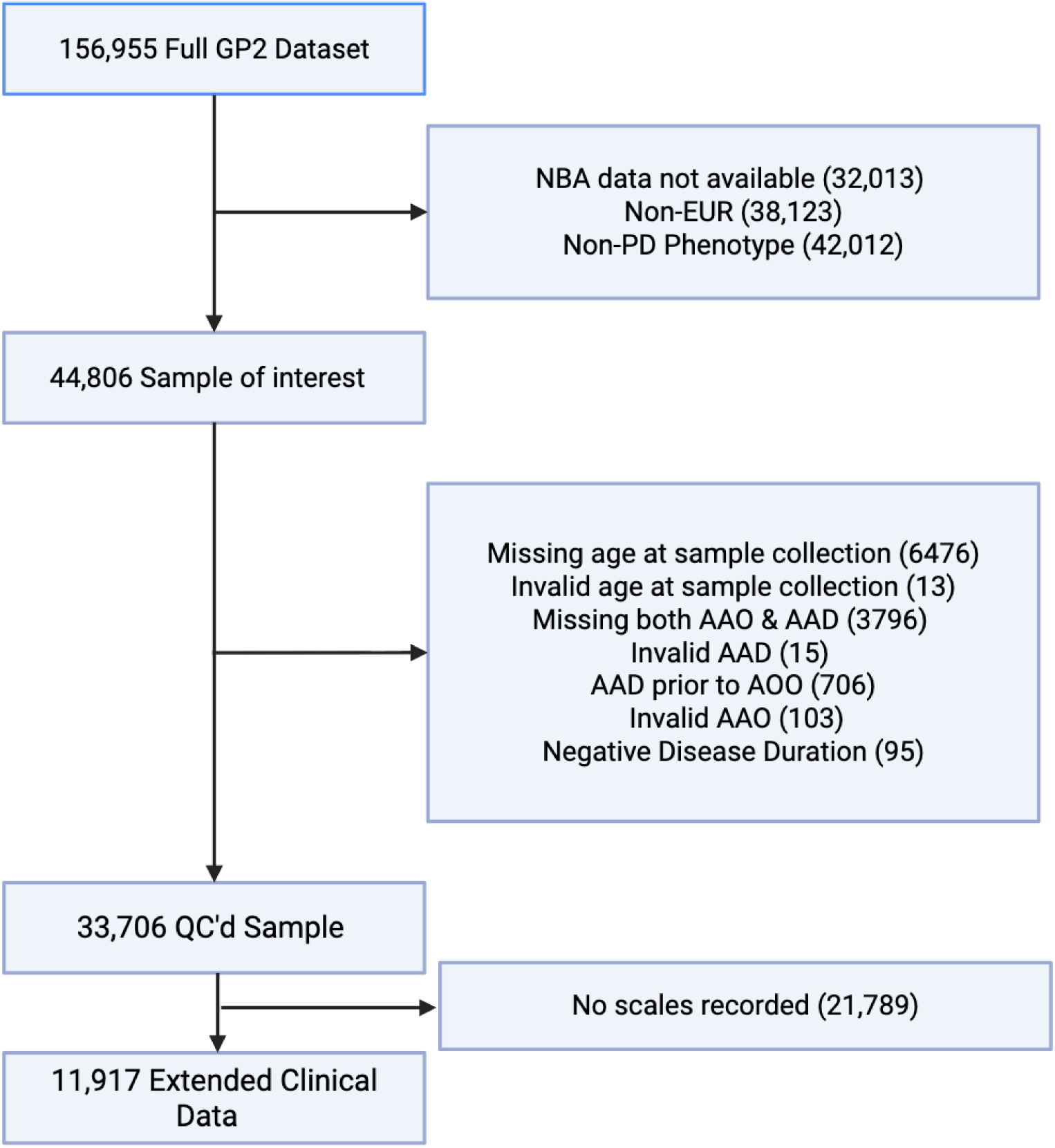
Flowchart showing sample inclusion criteria and quality control steps with sample counts. Although 11,917 samples are selected, the final sample number after genetic QC was 11,881.

**Figure S3.**
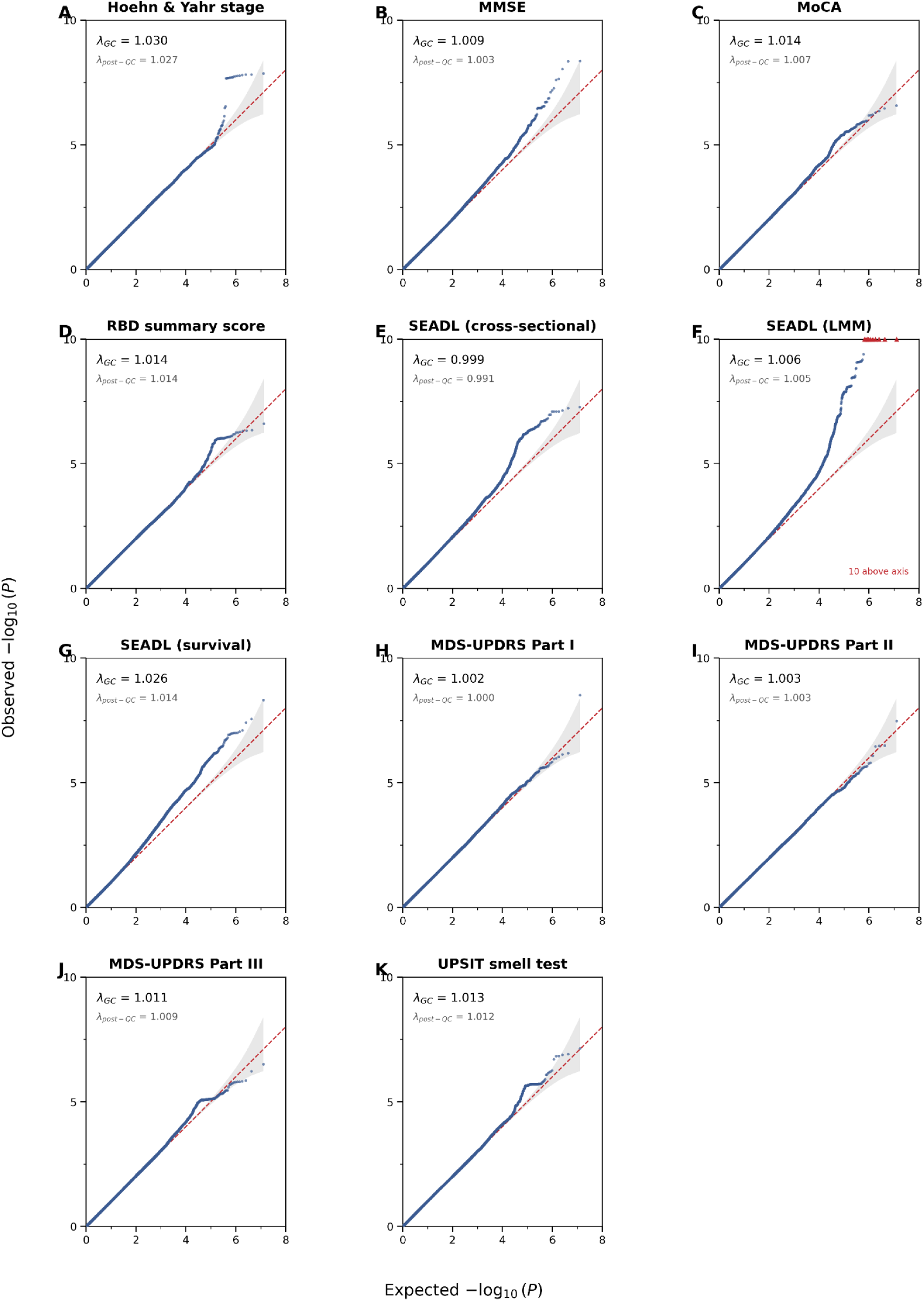
GWAS meta-analysis QQ plots and genomic inflation factor (lambda) for each clinical scale. SEADL analyses are either cross-sectional, longitudinal LMM-GALLOP (LMM) or CoxPH (survival).

**Figure S4.**
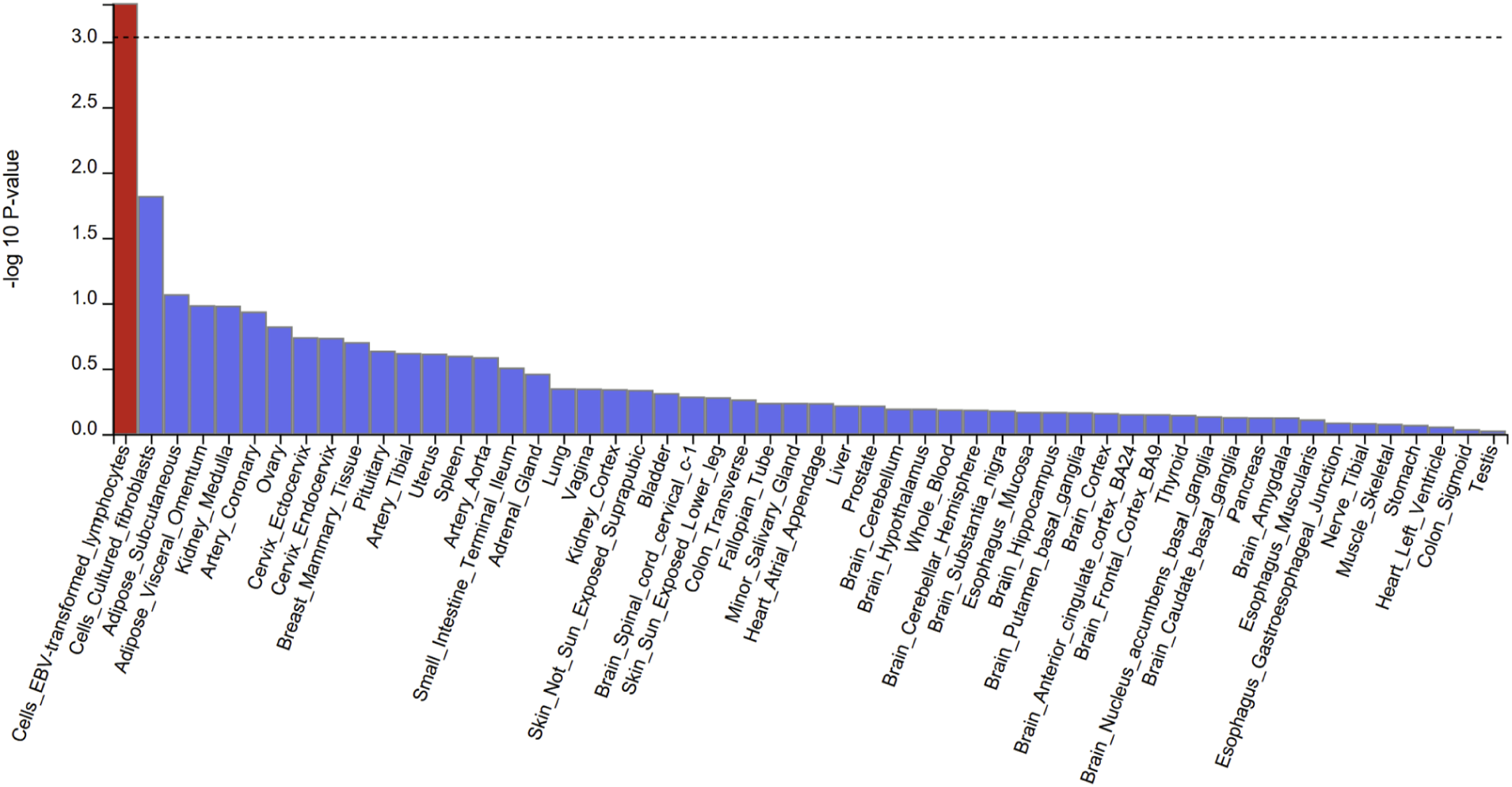
MDS-UPDRS Part II MAGMA GTEx v8 tissue expression plot.

**Figure S5.**
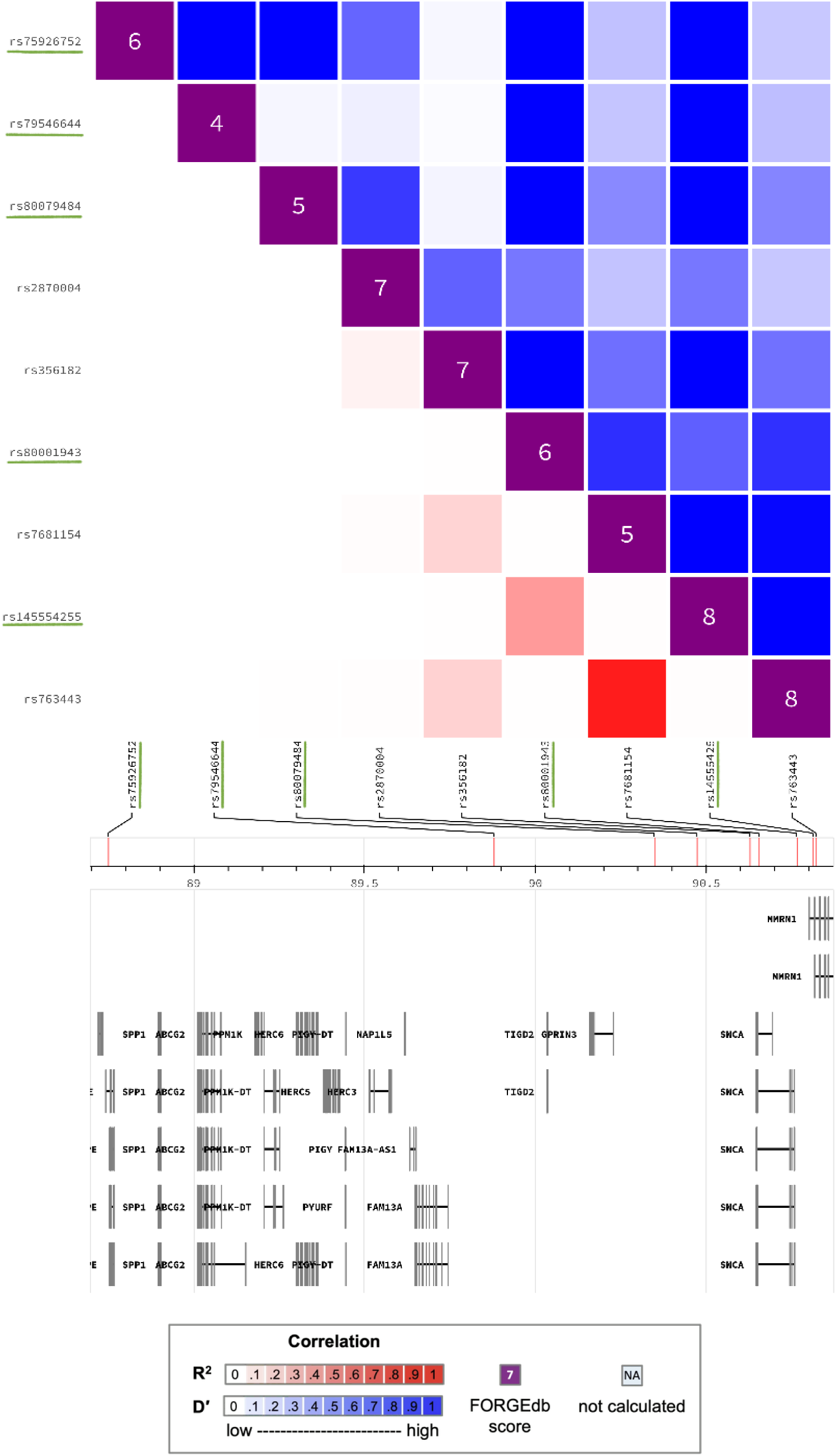
LD-link plots showing the SEADL LMM-GALLOP genome-wide significant chromosome 4 loci (green) and four main common *SNCA* PD-risk variants. The LD-link LD-matrix function was used to create a linkage disequilibrium matrix based on the European ancestry population. The four common *SNCA* PD-risk variants are rs356182, rs763443, rs7681154, and rs2870004

**Figure S6.**
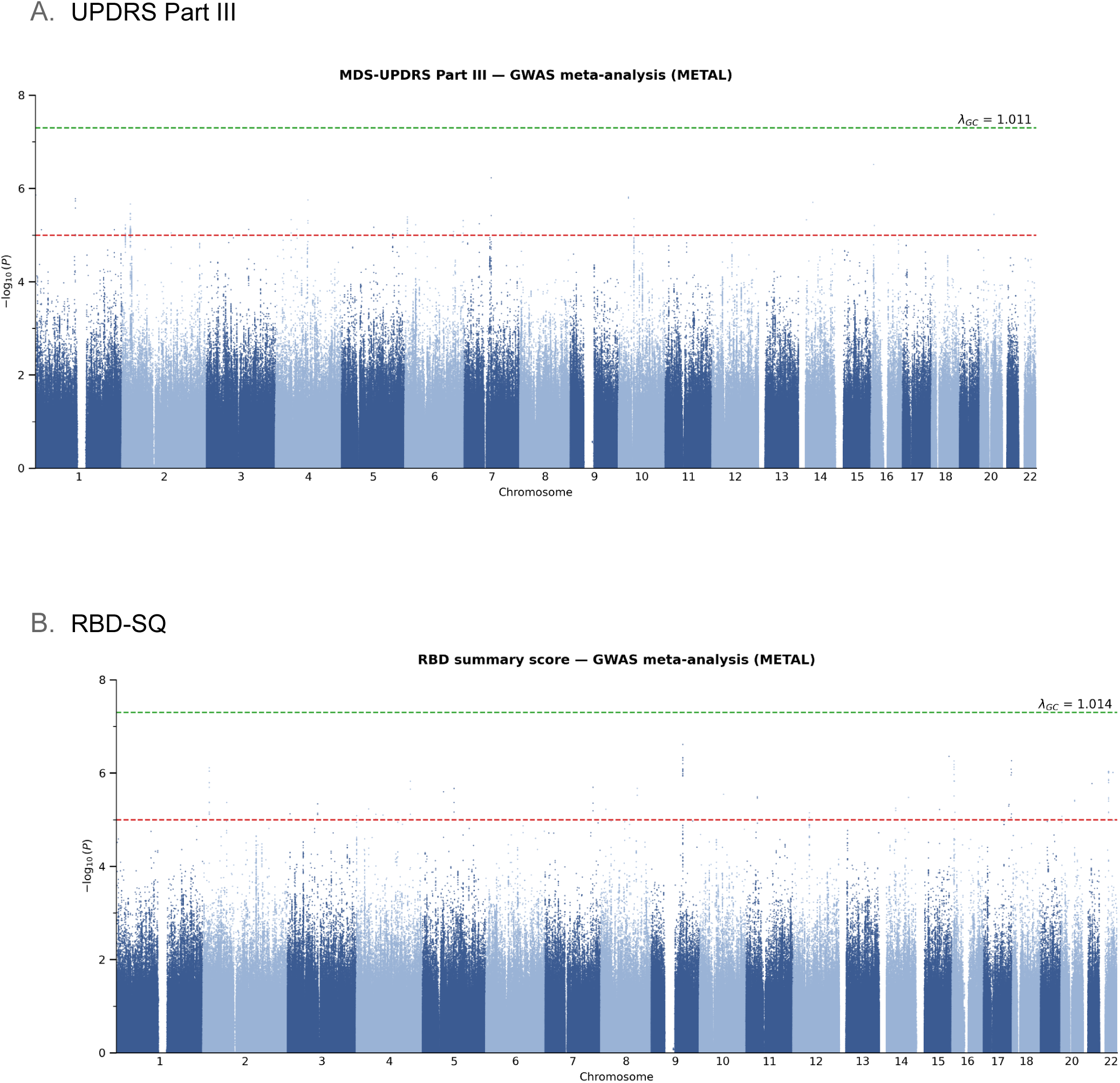
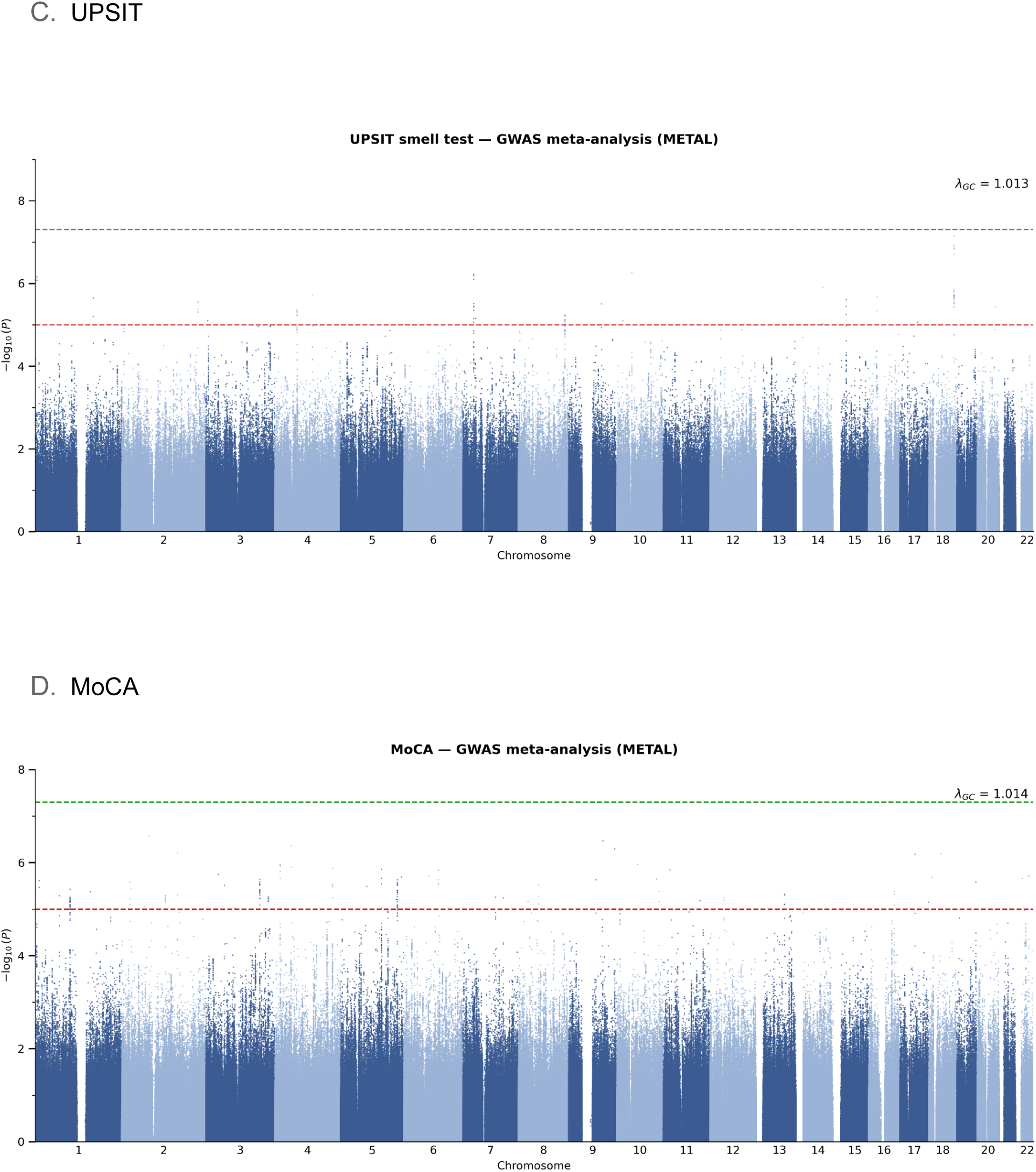
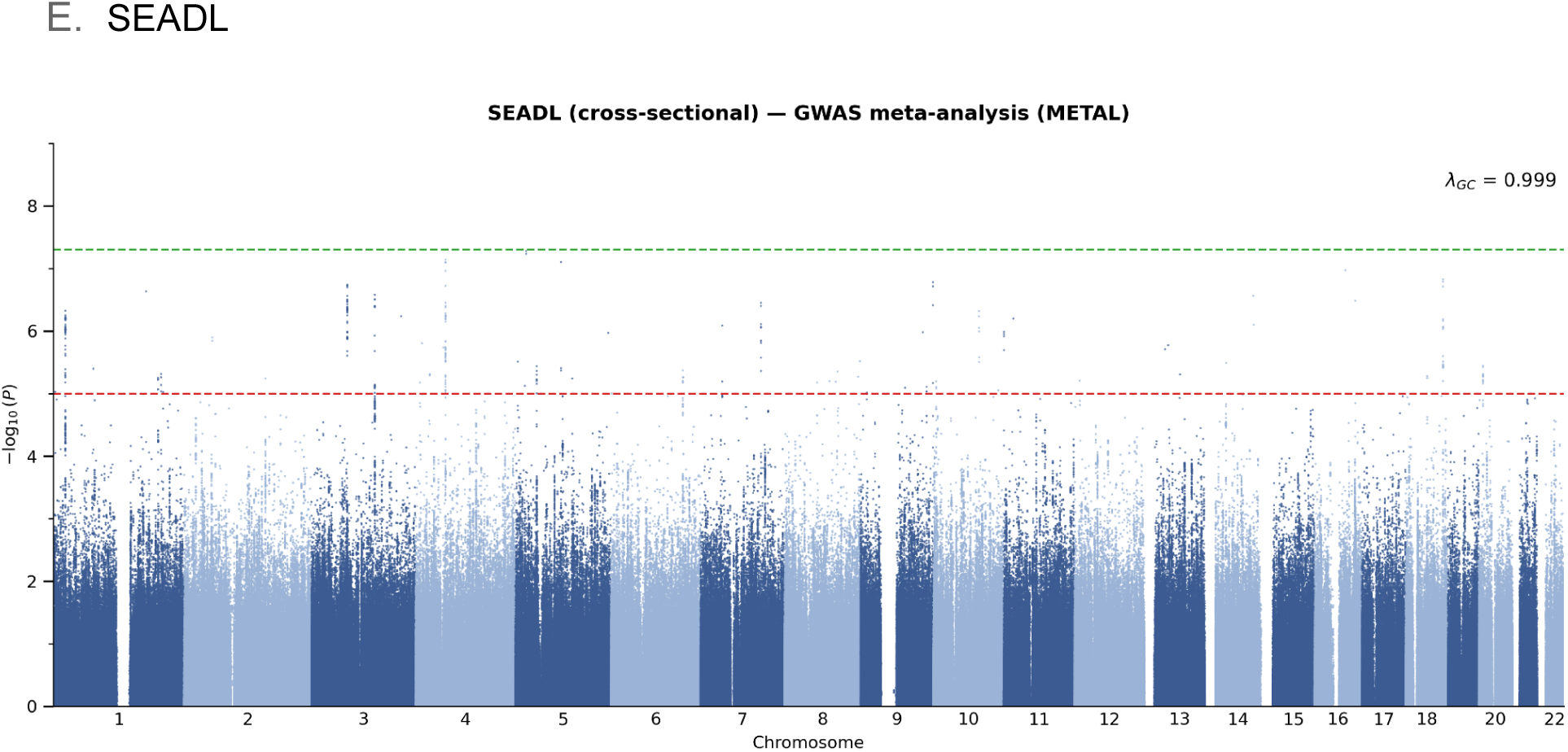
Non-significant GWAS meta-analysis Manhattan plots.

