## Supplementary Methods for "proGWAS*: a new tool from the Global Parkinson’s Genetics Program (GP2) to* conduct large-scale multi-phenotype genetic association analyses"

### *proGWAS* tool overview

Zenodo DOI: [https://zenodo.org/records/24497164](https://zenodo.org/records/24497164)

*proGWAS* has been developed so that anyone with a basic understanding of the command line can perform their analyses. Nextflow is supported on the main operating systems (Linux, Mac OS, and Windows through WSL2). We have hard-coded the amount of resources (CPUs and RAM) in the *proGWAS* configuration file needed for task completion (although these can be configured), and *proGWAS* implements an efficient caching approach so that very time-consuming sections only need to be run once when variations of a task need to be executed for the same input genetic data. For instance, when working with input data for a given study, if the number of genetic variants in the input is very high, the operation of loading the data and performing initial genetic data QC is time-consuming. As this step is generalisable across any GWAS, we save the arranged output of this process on a cache directory so that any subsequent run will skip this first step. Therefore, we can rapidly re-execute parts of the workflow of interest. Each step is encapsulated in a container via Docker or Singularity. Because we acknowledge many users might not have access to an HPC or a cloud-based platform, we provide a Nextflow configuration in *proGWAS* to support local (HPC or personal desktop) or Cloud-based executions of the workflow. This configuration file can be further customised by the user to utilise the job schedulers and cloud platforms that Nextflow supports for the workflow deployment.

### Workflow description

*proGWAS* can be divided into three main subworkflows summarised in Supplementary Figure 1.

The **preprocessing** step is the first subworkflow run using the *proGWAS* tool, in which data is prepared for the downstream analysis. Genetic data is processed to retain highly confidently imputed genotypes. We left-align and normalise indels, and also split multiallelic sites into biallelic records using bcftools. We generate plink2 genetic binary files as output. *proGWAS* standardises genetic data into build hg38. Therefore, if input files are provided in hg19 or other builds, *proGWAS* performs the liftover of genetic files using the LiftOver tool from UCSC (Casper et al. 2026). In addition, we ensure consistent representation of variants in the input VCFs by normalising genetic variants using vt normalise (Tan et al. 2015) and the FASTQ hg38 reference panel as a reference for the alignment. Lastly, genetic data are processed to remove singletons and duplicate variants, as well as to keep genotypes with high call rates. We accelerate this time-consuming first step by splitting the input genetic data at the chromosome level into multiple chunks of a defined number of SNPs, each based on the *chunk_flags* *proGWAS* argument.

Once the QC is completed for each data subset, we merge the chunks back into one chromosome file, and those into one unique genetic file containing all genetic variants for all chromosomes for all samples in the study. We generate BED and PGEN format files using plink2 software.

The **second step** of the workflow is to perform quality control that guarantees we only retain high-quality samples and genetic data for analysis. Samples with high genotyping missingness rates are removed, heterozygosity and ancestry outliers are pruned, and one individual of each pair of related individuals at the first-degree relative level is removed. Genetic variants that are not in Hardy-Weinberg equilibrium are excluded, as well as variants with a minimum allele count <20 (rare variants exclusion), typically equivalent to <0.5%. For interpretability, we provide descriptive plots highlighting the data processing during QC. For instance, we provide a scree plot showing the number of PCs that were included to decide which samples were selected as ancestry outliers, as well as a 3D plot showing the PCs distribution against a reference panel. We provide the sample list for samples that passed all QC steps in an h5 file.

The **third step** of the workflow is to run a **GWAS analysis** on the resulting QC data. The covariates and phenotype data are filtered to match samples that passed the QC stage using the h5 file from the QC step. In addition, new PCs are calculated on the final QC’d subset of data, and these are merged with the covariates file. Users can specify PCs as covariates, in which case the model will be fitted accordingly. Currently, three types of analyses are available in *proGWAS*: GLMs can be deployed to evaluate the effect of variants either on disease risk (case-control GWAS) or on disease severity measured by quantitative cross-sectional clinical instruments. CPH models (Cox 1972) can be used to determine the impact of genome-wide variants on survival based on a predefined outcome relevant to the disease under study. LMMs powered by GALLOP (Sikorska et al. 2018), in which we can evaluate the impact of genetics in both disease progression (slope-term) and severity (intercept-term), allowing for random sources of variation to account for unexplained heterogeneity at both disease presentation and progression. We exploit the Nextflow parallelisation capabilities by splitting the data into multiple chunks and running a GWAS on each chunk in parallel. In addition, *proGWAS* can be run simultaneously on many outcomes by parallelising the GWAS analysis of all outcomes specified on the *proGWAS pheno_name* argument. Finally, we merge all data into one file per outcome, and we generate the Manhattan and diagnostic plots (QQ plots) for all results.

### Inputs and outputs

*proGWAS* inputs are handled through a Yet Another Markup Language (YAML) file. We provide a thorough description of each *proGWAS* input file and argument on the GitHub page: https://github.com/GP2code/progwas-pipeline

We can group the workflow inputs into four main types:

1. **Data files.** Chromosome-level genetic VCF/PLINK input files, a covariates file, and a phenotype file are needed to run a *proGWAS* following multiple steps.
2. **Quality control arguments**. Even though the data QC is fully automated in *proGWAS*, and we provide recommended QC metrics, we grant users full control of parameters to make decisions on data quality at both the sample and the genetic level. For instance, users can specify the r-squared threshold to filter out genetic variants with low imputation confidence, the minor allele frequency and count of variants to retain for analysis, the kinship parameter to decide the accepted relatedness between each pair of samples from the input, the ancestries to be included in analysis, and the assembly of the input genetic data to infer whether genetic data liftover is necessary or not. Finally, we also provide a variable to enable users to decide how to create the chunks of genetic files at the chromosome level. Based on this variable, chromosome-level data is split into chunks of N genetic variants, enabling Nextflow to create a parallelisation backend to run the genetic quality control.
3. **GWAS model parameters**. In a generalisable way across all the models, we allow users to specify the covariates and phenotypes, as well as the ability to perform a separate GWAS for each study code based on a study grouping variable. *proGWAS* supports running one model at a time. We provide boolean (True or False) variables to specify whether to use the gallop-powered linear mixed-effects (LMM) model, the Cox Proportional Hazards (CPH) model, or the Generalised Linear Model (GLM) model. More specifically, for the LMM models, which are meant to be hierarchical and grouped at the individual level, we provide a time variable to specify the time point at which each record was taken for each sample ID. Similarly, for the CPH model, this time variable is used to specify the time for individuals to reach the outcome or censoring. We also provide a variable to customise the GWAS results output name.
4. **Cache and results directory**. The *dataset* argument is used in *proGWAS* to create a folder in which we save the multiple outputs of the *proGWAS* workflow, as well as a cache directory where we save intermediary output files that could be reused in other analyses with the same input genetic and clinical data files. Once the *proGWAS* workflow is completed, a results directory is generated that contains the following **output** files:
   - Diagnostic plots (Q-Q plot, PCs scree plot, 2-D PCs plots)
   - GWAS results (Manhattan plot and a TSV file with all GWAS SNP-level results).
   - Operation logs (log file for merging operations after the preprocessing step and log file for the PC inference).

### Description of *proGWAS* supported statistical models

**Generalised linear model (GLM)**: GLM is a generalisation of linear regression. GLM can model dependent variables with any type of distribution (as opposed to simply normal distributions required in linear regression). They make use of a link function of the response variable which varies linearly with the predictors. Likewise, GLMs unify various models such as linear regression and logistic regression. In case-control studies, in which we have a binary response (disease or healthy condition), or in other words, a Bernoulli variable, a linear regression model is not suitable under this distribution, as probabilities are bounded on both ends. The log-odds function serves as a link function between the probability and the linear regression expression. This is thanks to the fact that the log-odds function ranges between $(-\infty,+\infty)$, as we said earlier, so that linear regression can be applied, and once coefficients are estimated through linear regression, the log-odds can be easily converted back into probabilities.

**Mixed effects model (LMM) powered by GALLOP**: A LMM is an extension of the ordinary least-squares (OLS) regression. LMMs are particularly useful when working with hierarchical data such as patient-based longitudinal measures, as the variability in the outcome variable can be studied at two levels, that is, within groups (i.e. individual patient serial observations), or between groups (patients with and without a candidate predictor variable, in this case a single nucleotide variant across patients). In this type of data, one participant provides multiple data points; hence the OLS model assumption that outcomes are selected independently and randomly from the population is not met, as patient-level observations are not independent. LMMs mitigate this assumption, making modelling of correlated data possible. LMMs incorporate fixed and random effects. Fixed effects match those from OLS or MLR, as they are parameters associated with each covariate that do not vary across all individuals in the study (including the effect of the SNP under investigation in genetic analyses), whereas random effects are parameters that account for unexplained variability (including differences between individuals that are reflected in multiple longitudinal assessments). Random variability can be included at two levels: the intercept and the slope. With a random intercept, we allow for differences in intercept between the population average and the per-individual average. With a random slope, we allow for differences between the population average slope and the individual slope. Therefore, in LMMs, the parameters are no longer fixed, but have a variation around their mean values, and this usually provides a better fit and explains more variation than strategies based on OLS regression models to incorporate hierarchical data.

In *proGWAS,* we run GWASs on longitudinal data through the **GALLOP** (Genome-wide Analysis of Large-scale Longitudinal Outcomes using Penalisation) algorithm, which decreases the time spent by three orders of magnitude as compared to the application of LMMs through lme4. This is achieved by first estimating the variance on an LMM without adding SNPs in the model. Because the effect of a SNP on the output is expected to be small, they made the assumption that the variance of the mixed model would not change significantly after adding a SNP. Then, a large system of linear equations is constructed using the equivalence between a mixed model and penalised least squares. This results in a very sparse system so that with careful organisation of the equations, a solution is achieved fast.

**Cox proportional hazards model (CPH):** The Cox model is another type of statistical model to measure the relationship between the survival of a patient based on reaching a predefined outcome and some covariates of interest that may influence the survival time. The interpretation of the outcome-covariate relationship is done through the hazard rate, which is the event rate at a time point (t) conditioning on surviving at least until that time point (t). A covariate coefficient greater than zero equals a hazard ratio greater than one, which indicates that the value of that covariate increases, the event hazard increases, and therefore the survival time decreases as well. Cox models are used in genetic association studies to assess the impact of patients carrying a certain genotype, and the impact on survival time while adjusting for confounding variables such as age. There is one assumption for Cox models to generate valid results, and it is that the proportional hazards must be constant during the study length. So, if the hazards of a given genotype on the subject are not constant over time, then conclusions about the survival time and outcome relationship through Cox models would not be valid, and the model should be rejected.
